# Blood-stage malaria vaccine candidate R78C+RH5.1/Matrix-M in healthy UK adults; an open-label, non-randomised, first-in-human, single-centre, phase 1a trial

**DOI:** 10.64898/2026.12.23.26371270

**Authors:** Jo Salkeld, Sarah E. Silk, Thomas W. Roberts, Ellie C. Baker, Megan Baker, Nicola Greenwood, Melanie Etti, Andrew D. S. Duncan, Barnabas G. Williams, Ababacar Diouf, Cassandra A. Rigby, Francesca Byrne, Dimitra Pipini, Doris Quinkert, Jennifer K. van Heerden, Jordan R. Barrett, Megha Nair, Laty G. Thiam, Mariama N. Pouye, Elon Atlaw, Cyrianne S. Keutcha, Kelly A. Hagadorn, Aboubacar Ba, Marietou Ndiaye, Mame Diarra Bousso Ba, Xinyan Wei, Laure S. L. M’Polo, Phuong Thao Pham, Kyra Holliday, Benjamin Marshall, Timothy Winks, Lloyd D. W. King, Hannah Davies, David Pulido, Anette Strøbæk, Charlotte Dyring, Stine B. Clemmensen, Rebecca Ashfield, Randall S. MacGill, Ashley J. Birkett, Lorraine A. Soisson, Alison M. Lawrie, Ruth O. Payne, Katherine Skinner, Rachel E. Cowan, Jee-Sun Cho, Carole A. Long, Kazutoyo Miura, Amy K. Bei, Simon J. Draper, Carolyn M. Nielsen, Angela M. Minassian

**Affiliations:** Department of Paediatrics, University of Oxford, Dorothy Crowfoot Hodgkin Building, Oxford, OX1 3QU, UK; Centre for Clinical Vaccinology and Tropical Medicine, Jenner Institute, University of Oxford, Old Road Campus, Oxford, OX3 7LE, UK; Kavli Institute for Nanoscience Discovery and Department of Biochemistry, Dorothy Crowfoot Hodgkin Building, University of Oxford, Oxford, OX1 3QU, UK; Laboratory of Malaria and Vector Research, NIAID/NIH, Rockville, MD 20852, USA; Department of Integrative Structural and Computational Biology, The Scripps Research Institute, La Jolla, CA, USA; Department of Epidemiology of Microbial Diseases, Yale School of Public Health, New Haven, CT, USA; G4 Malaria Experimental Genetic Approaches & Vaccines, Pôle Immunophysiopathologie et Maladies Infectieuses, Institut Pasteur de Dakar, Dakar, Senegal; Division of Clinical Medicine, School of Medicine and Population Health, University of Sheffield, UK; ExpreS2ion Biotechnologies, Agern Allé, 12970 Hørsholm, Denmark; Center for Vaccine Innovation and Access, PATH, Washington, DC 20001, USA; USAID, 1300 Pennsylvania Avenue NW, Washington, DC 20004, USA; National Institute for Health and Care Research Biomedical Research Centre: Oxford, UK; Vaccine Research Center, NIAID/NIH, Bethesda, MD 20814, USA

## Abstract

**Background:** An effective vaccine against the blood-stage of *Plasmodium falciparum,* if combined with the licensed pre-erythrocytic vaccines, may improve protection against clinical malaria and reduce severe disease. RH5.1/Matrix-M is the most advanced blood-stage vaccine clinically, giving partial efficacy against clinical malaria in African children in a Phase 2b trial. R78C, a novel blood-stage vaccine candidate, given alone or in combination with RH5.1 and formulated with the Matrix-M^®^ adjuvant, is now being assessed for safety and immunogenicity in a first-in-human trial, following promising pre-clinical evaluation.

**Methods:** We conducted a non-randomised, open-label, Phase 1a, single-centre UK trial of R78C and/or RH5.1/Matrix-M. We recruited healthy, malaria-naïve adults (18-45 years) to receive one of: i) 10 μg R78C in a 0-1-6-month regimen (“Delayed R78C”); ii) 10 μg R78C + 10 μg RH5.1 in a 0-1-6-month regimen (“Delayed R78C+RH5.1”); iii) 10 μg RH5.1 in a 0-1-2-month regimen (“Monthly RH5.1”); or iv) 10 μg R78C + 10 μg RH5.1 at 0 and 1 months, followed by 10 μg R78C at 6 months and 10 μg RH5.1 at 7 months (“Delayed, split R78C+RH5.1”). All doses were given with 50 μg Matrix-M® adjuvant. Primary safety outcomes were solicited and unsolicited adverse events after each vaccination, and serious adverse events during the study period. The secondary immunogenicity outcome measures were the serum antibody (ELISA) response to each antigen and the percentage in vitro growth inhibition activity (GIA) using purified total IgG. All participants receiving at least one dose of vaccine were included in the primary analyses. This trial is registered at ClinicalTrials.gov, NCT05385471, and is now complete.

**Findings:** Between Feb 1, 2023, and Dec 7, 2023, we recruited 33 adults (eight per group plus one replacement participant in the final group). 32/33 (97%) participants completed the vaccination series and 30/33 (91%) completed 6-18 months of follow-up following the final vaccination. Vaccinations were well-tolerated across all groups, with no serious adverse events during the trial. Antigen-specific serum IgG antibody responses were induced by vaccination and purified total IgG showed *in vitro* GIA against both laboratory-adapted *P. falciparum* and field isolates. Participants vaccinated with a delayed third dose regimen of R78C+RH5.1/Matrix-M demonstrated significantly higher GIA compared to R78C or RH5.1 alone.

**Interpretation:** R78C, given alone or in combination with RH5.1, with Matrix-M^®^ adjuvant shows an acceptable safety profile in malaria-naïve adults. The delayed combination R78C+RH5.1 groups give the highest GIA in this study, higher than either vaccine given alone, with 6/16 (38%) participants exceeding the level of GIA associated with protection in non-human primate challenge studies. This is the highest GIA reported in UK adults to-date. GIA was also maintained against genetically diverse field isolates. These data strongly support onward assessment of R78C+RH5.1/Matrix-M in malaria-exposed individuals as part of a multi-stage malaria vaccination strategy.

**Funding:** OptiMalVax, an EC Horizon 2020 project, the National Institute for Health and Care Research Oxford Biomedical Research Centre, the Division of Intramural Research, National Institute of Allergy and Infectious Diseases.

**Research in Context:** *Evidence before this study:* Although two partially effective *Plasmodium falciparum* malaria vaccines (anti-sporozoite vaccines RTS,S/AS01 and R21/Matrix-M) are now approved, a vaccine with higher efficacy against severe disease and death in African children is still needed. A multi-stage vaccine approach where an approved anti-sporozoite vaccine is combined with a blood-stage malaria vaccine component, is widely regarded as the most promising strategy to achieve this goal, with the blood-stage component providing a second line of defence when sporozoite immunity fails. However, development of an effective blood-stage vaccine has proved exceptionally challenging. We searched PubMed for research articles using the terms “malaria vaccine” AND “blood stage” AND (“phase 1-2b” OR “phase ii”). No date or language filters were applied. Seven blood-stage vaccine candidates that have reached field efficacy trials were identified: SPf66, Combination B, FMP1/AS02, AMA1-C1/Alhydrogel, FMP2.1/AS02_A_, GMZ2/Alum, and RH5.1/Matrix-M. Trials of the first six vaccine candidates reported either no or minimal efficacy or evidence of strain-specific efficacy linked to target antigen polymorphism. Identification of the highly conserved and essential RH5 target antigen, part of a larger pentameric invasion complex on the *P. falciparum* blood-stage merozoite, has reinvigorated this field; we previously reported that RH5.1/Matrix-M given in a delayed third dose regimen gave 55% (95% CI 20-75%) efficacy against clinical malaria in Burkinabe children aged 5-17 months over 6 months following vaccination. R78C is a soluble protein vaccine targeting RIPR and CyRPA – two additional, essential and highly conserved proteins in the same pentameric invasion complex as RH5. We recently reported pre-clinical studies showing that the combination of R78C with RH5.1 (given with Matrix-M^®^ adjuvant), resulted in higher *in vitro* parasite growth inhibition activity (GIA) than RH5.1/Matrix-M alone.

*Added value of this study:* This Phase 1a trial reports first-in-human data of vaccination with R78C, given alone or in combination with RH5.1, with the Matrix-M^®^ adjuvant. We showed that vaccination was well-tolerated in healthy malaria-naïve adults across the different regimens. Notably, the combination of R78C+RH5.1/Matrix-M gave the highest GIA seen in malaria naïve-adults to date, with some malaria-naïve participants exceeding the level of GIA associated with protection in non-human primate challenge studies for the first time.

*Implications of all the available evidence:* The data from this trial suggest that the addition of R78C to the leading blood-stage malaria vaccine candidate RH5.1/Matrix-M leads to higher levels of functional antibody which may increase protection against clinical malaria. As a result of this, R78C+RH5.1/Matrix-M has progressed to a Phase 1b age de-escalation trial in Tanzania (with a malaria challenge in adults), and a Phase 2a challenge trial in UK adults. In addition, R78C, RH5.1, and the pre-erythrocytic vaccine R21/Matrix-M are undergoing assessment as a multi-stage combination in Phase 1/2b trials in Burkina Faso.

## Introduction

Malaria continues to pose a significant global health challenge, with 287 million cases and 634,000 related deaths reported worldwide in 2025, 96% of these caused by *Plasmodium falciparum*.^1^ Although significant gains have been made by conventional malaria control methods, these are threatened by resistance to antimalarials and insecticides and progress has stalled in recent years. Developing an effective vaccine against *P. falciparum* malaria is, therefore, crucial for malaria elimination efforts. A major milestone for the field has been the recent licensure of two malaria vaccines, RTS,S/AS01^2^ and R21/Matrix-M,^3^ for use in children from 5 months of age living in moderate to high areas of transmission. Both are pre-erythrocytic, anti-sporozoite vaccines, which aim to block hepatocyte invasion, thus requiring sterile immunity to prevent the disease-causing blood-stage. Blood-stage vaccines, which aim to prevent merozoite invasion of erythrocytes, present an important and complementary approach to improving this protection, and could provide a second line of defence when sporozoite immunity fails or wanes, as part of a combination multi-stage vaccine strategy.^4^

Development of an effective blood-stage vaccine has been challenging, with early vaccines showing either no or strain-specific efficacy due to target antigen polymorphism.^5–10^ The *P. falciparum* RH5-CyRPA-RIPR (RCR) hetero-trimeric invasion complex (part of a larger pentameric complex^11^) is the current leading blood-stage vaccine target.^12^ Unlike previous targets, it consists of three highly conserved proteins which are essential for parasite invasion of erythrocytes; reticulocyte-binding protein homologue 5 (RH5)^13^ forms an essential interaction with basigin on the erythrocyte surface, with cysteine-rich protective antigen (CyRPA)^14^ forming a bridge between RH5 and RH5-interacting protein (RIPR).^15,16^

A soluble protein vaccine candidate called “RH5.1”, targeting RH5, is the most advanced blood-stage vaccine candidate clinically. We previously reported that RH5.1 was the first blood-stage vaccine candidate to slow parasite growth in a controlled human malaria infection (CHMI) study and demonstrated that *in vivo* growth inhibition of parasites correlates with *in vitro* IgG-mediated neutralisation, or “growth inhibition activity” (GIA), supporting a correlate of protection previously established in *Aotus* monkeys.^17,18^ We subsequently reported the results of a Phase 2b trial of RH5.1, given with Matrix-M^®^ adjuvant, where a delayed third dose regimen (0-1-5-month) of the vaccine gave 55% efficacy (95% CI 20 to 75%; p=0.0071) against clinical malaria in Burkinabe children over 6 months.^19^

Vaccines targeting RIPR and CyRPA have not previously been tested in a clinical trial. We recently reported the development of R78C, a soluble protein vaccine candidate consisting of RIPR EGF-like domains 7-8 conjugated to full-length CyRPA, which, when combined with RH5.1 and given with Matrix-M^®^ adjuvant, improved the *in vitro* GIA in rat studies in comparison to RH5.1/Matrix-M alone.^20^

Here, we therefore assessed the safety, reactogenicity and immunogenicity of R78C, given alone or in combination with RH5.1, with Matrix-M^®^ adjuvant, in healthy, malaria-naïve UK adults.

## Methods

### Study Design and Participants

We conducted a non-randomised, open-label, first-in-human, Phase 1a trial (called “VAC089”) of blood-stage malaria candidate vaccine R78C, alone or in combination with RH5.1, given with Novavax’s Matrix-M^®^ adjuvant. The trial was conducted at the Centre for Clinical Vaccinology and Tropical Medicine at the University of Oxford in the United Kingdom.

Healthy, non-pregnant, non-breastfeeding, malaria-naïve adults aged 18-45 years were eligible for enrolment. Participants were asked to self-report their sex. Effective contraception was required for participants of childbearing potential until three months after the final study vaccination. Full inclusion and exclusion criteria are given in the appendix (pp 6-7). Each participant signed an informed consent form prior to enrolment and consent was verbally confirmed at each vaccination. Recruitment was into four groups based on timing of enrolment.

The VAC089 trial was conducted in accordance with the Declaration of Helsinki 2013 and Good Clinical Practice. It was funded by OptiMalVax (a European Commission Horizon 2020 project), the National Institute for Health and Care Research Oxford Biomedical Research Centre and the Division of Intramural Research, National Institute of Allergy and Infectious Diseases. The trial was approved by the London - Harrow Research Ethics Committee (ref 22/LO/0715), the Medicines & Healthcare products Regulatory Agency (ref CTA 21584/0461/001-0001) and was registered on ClinicalTrials.gov (NCT05385471).

### Procedures

The RH5.1 soluble protein was produced and purified to Good Manufacturing Practice (GMP) standard as previously reported.^21,22^ The R78C soluble protein^20^ was expressed from a stable *Drosophila* S2 cell line (ExpreS2ion Biotechnologies, Denmark) and then produced and purified to GMP standard by GenIbet Biopharmaceuticals (Oeiras, Portugal) using a highly similar process to RH5.1. Both proteins were mixed with Matrix-M^®^, a potent, saponin-based adjuvant produced by Novavax AB (Uppsala, Sweden), immediately prior to administration.

Participants were recruited into four groups (appendix p 19). Recruitment began with eight participants who received 10 µg R78C in a 0-1-6-month delayed third dose regimen (“Delayed R78C”). A further eight participants received the combination of 10 µg R78C + 10 µg RH5.1 in a delayed third dose regimen (“Delayed R78C+RH5.1”). Eight participants received 10 µg RH5.1 in a 0-1-2-month monthly regimen as a comparison group (“Monthly RH5.1”). Finally, eight participants received two doses of 10 µg R78C + 10 µg RH5.1 at 0-1-months, followed by 10 µg R78C at month 6 and 10 µg RH5.1 at month 7 (“Delayed, split R78C+RH5.1”). All vaccinations were given with 50 µg Matrix-M via the intramuscular route. An independent Data Safety Monitoring Committee reviewed the safety profile after each of the first two first-in-human vaccinations in the “Delayed R78C” and “Delayed R78C+RH5.1” groups (appendix pp 7-11).

The BIO-002 trial (ClinicalTrials.gov NCT06141057), a Phase 1a trial of RH5.1/Matrix-M, was conducted in parallel to the VAC089 trial in Sheffield, UK. This trial administered 10 µg RH5.1 with 50 µg Matrix-M^®^ adjuvant to healthy UK adults in a 0-1-6-month delayed third dose regimen, and is referred to here for comparison (“Delayed RH5.1”).^22^

Following each vaccination, participants were reviewed in the clinic on days 1, 7, 14 and 28. In addition, participants completed an e-diary for 28 days following each vaccination. Safety blood samples were taken at each of these visits except day 1 post-vaccination and immunology blood samples were taken at each visit, except day 7 post-first and second vaccination for the “Delayed R78C”, “Delayed R78C+RH5.1” and “Delayed, split R78C+RH5.1” groups. Participants in the “Delayed R78C”, “Delayed R78C+RH5.1” and “Delayed, split R78C+RH5.1” groups attended the clinic and had immunology bleeds at 2, 3, 4 and 6 months post-final vaccination. Participants in the “Monthly RH5.1” group attended the clinic at 3, 4 and 6 months post-final vaccination and also at the later timepoints of 12 and 18 months post-final vaccination (appendix pp 20-23).

### Outcomes

The primary objective for the study was to assess the safety of R78C and/or RH5.1 with Matrix-M in healthy adults (appendix p 13). Solicited adverse events (AEs) were collected for 7 days post-vaccination, unsolicited AEs were collected for 28 days post-vaccination and serious adverse events were collected throughout the study. We assessed the probable cause and grade of adverse events (appendix pp 24-27). Unsolicited adverse events were classified according to the Medical Dictionary for Regulatory Activities (version 29.0).

The secondary objective was to assess the humoral immunogenicity of R78C and/or RH5.1 with Matrix-M in healthy adults (appendix p 13). Secondary outcome measures included the serum ELISA response to each antigen and *in vitro* GIA using purified total IgG.

### Statistical analysis

We aimed to assess the safety and immunogenicity of R78C and/or RH5.1 with Matrix-M. Group size was chosen to allow safety assessment via descriptive analysis of adverse events after vaccination, rather than testing for statistical differences between groups.

Limited statistical comparisons for immunological outcomes were conducted within and between groups to support comparison before and after vaccination. Considerations were given to the small size of study groups for between-group comparisons. Immunological data were analysed using GraphPad Prism (version 10.6.1 for Windows; GraphPad Software, Boston, MA USA) using non-parametric two-tailed tests with the type I error rate set at 0.05. Specifically, Kruskal-Wallis tests with Dunn’s correction for multiple comparisons were performed for inter-group comparisons of post-vaccination responses as measured by ELISA or GIA at key time points pre-specified in the VAC089 Statistical Analysis Plan. Additional Kruskal-Wallis tests are indicated as post-hoc in figure legends (Figure 2 and 3 and appendix pp 39 and p 40) and follow the same principles, i.e. two-sided non-parametric testing with a type I error rate set at 0.05, and correction for multiple comparisons if relevant.

## Results

We recruited participants between February 1 and December 7, 2023. 53 participants were screened and 33 enrolled (62%) (Figure 1). One participant in the “Delayed, split R78C+RH5.1” group withdrew for personal reasons between the first and second vaccinations and was replaced. Out of specification results for the Matrix-M^®^ adjuvant during routine stability testing required two vaccination pauses, resulting in deferred vaccination for some participants (appendix pp 28-29). This meant that final vaccinations for the “Delayed R78C” group were deferred by approximately 3 months, resulting in a 0-1-9-month vaccination schedule. One participant in the “Delayed R78C+RH5.1” group was also affected, receiving their vaccinations in a 0-1-7-month schedule. The second vaccination for one participant in the “Delayed, split R78C+RH5.1” group was deferred by approximately 4 months, resulting in a 0-5-10-11-month vaccination schedule. There was a second pause affecting one participant in the “Delayed, split R78C+RH5.1” group. This participant received their third vaccination approximately 4 weeks later than planned due to an elective paraumbilical hernia repair and their final vaccination was deferred by an out of specification result by approximately 5 weeks, resulting in a 0-1-7-9 month vaccination schedule. All other participants completed the study vaccinations as scheduled. The final study vaccination was administered on September 3, 2024. There were two withdrawals during the follow-up period, both for personal reasons. One participant in the “Monthly RH5.1” group withdrew approximately 2 months after the final vaccination, and another withdrew prior to the final 18-month post-final vaccination visit. All other participants completed follow-up out to 6 months post-final vaccination in the “Delayed R78C”, “Delayed R78C+RH5.1” and “Delayed, split R78C+RH5.1” groups, and out to 18 months post-final vaccination in the “Monthly RH5.1” group. The final study visit took place on March 2, 2026.

**Figure 1.**
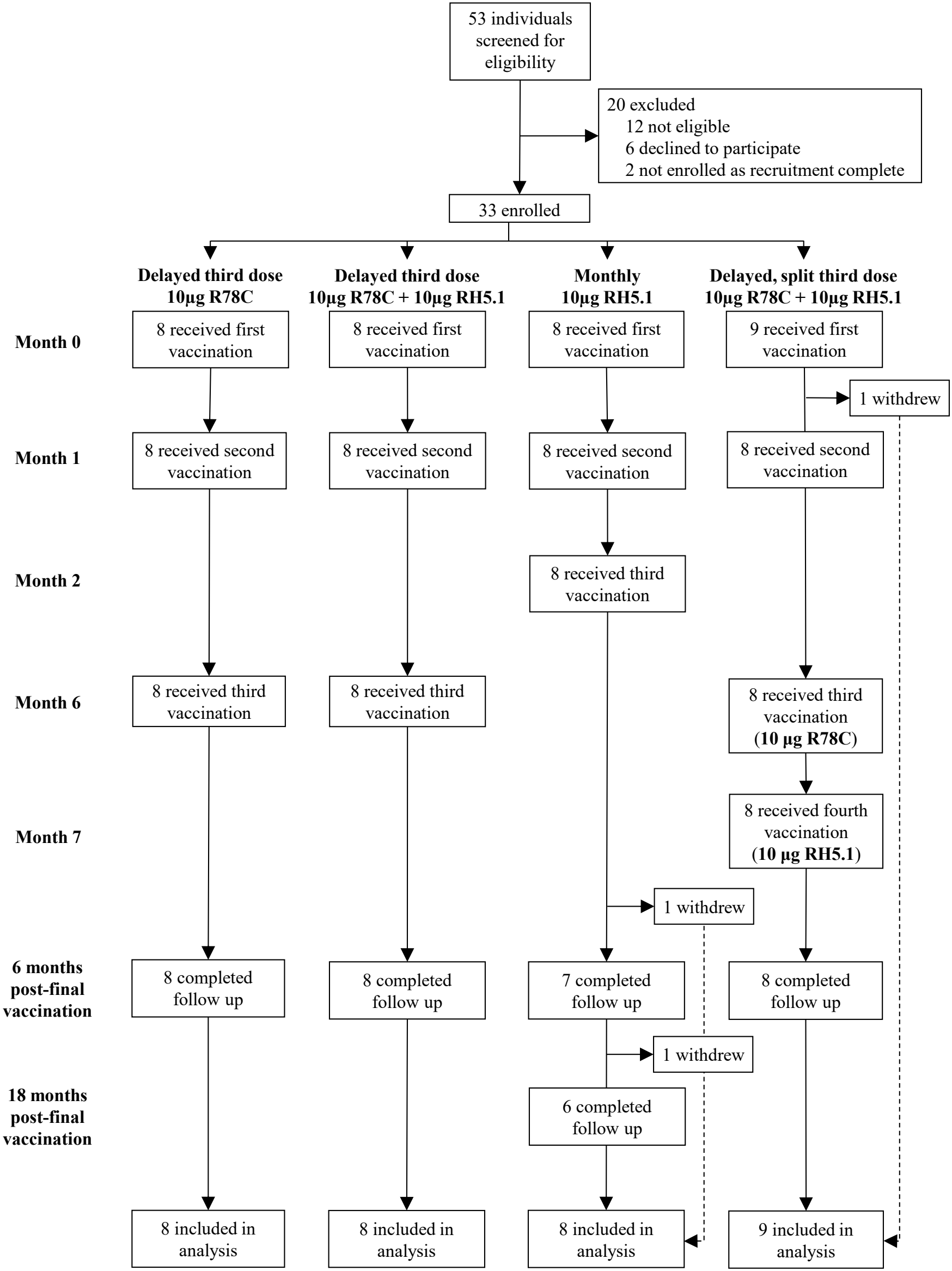
Trial profile. Nominally, the delayed third dose 10 μg R78C group received three R78C vaccinations at 0, 1 and 6 months; the delayed third dose 10µg R78C + 10µg RH5.1 group received three R78C + RH5.1 vaccinations at 0, 1 and 6 months; the monthly 10µg RH5.1 group received three RH5.1 vaccinations at 0, 1 and 2 months; and the delayed, split third dose 10µg R78C + 10µg RH5.1 group received two R78C plus RH5.1 vaccinations at 0 and 1 months, followed by R78C alone at 6 months and RH5.1 alone at 7 months. All doses of R78C and/or RH5.1 were administered with 50 μg Matrix-M^®^ adjuvant. The main reason for participant withdrawal was consent withdrawal, which was not due to adverse experience. One participant in the delayed, split third dose group withdrew consent after the first study vaccination and was replaced. All other participants completed all study vaccinations. Two participants in the monthly RH5.1 group withdrew for personal reasons prior to completion of the long-term follow-up visits. All participants who received at least a single dose of R78C and/or RH5.1 with Matrix-M were analysed as part of the safety and immunogenicity cohorts.

For both out of specification results for Matrix-M^®^ adjuvant, a detailed risk assessment compiled by the Chief Investigator and manufacturer (Novavax), and reviewed by The Sponsor and the UK MHRA, judged there to have been no impact on participant safety or immunogenicity of the previously administered adjuvant. The first result involved increased turbidity and vaccinations resumed with a new Matrix-M adjuvant batch. The second result was a slight reduction in the concentration of Matrix-C component within Matrix-M adjuvant. Based on prior safety and immunogenicity data the lower acceptance limit was revised and vaccinations continued with the existing batch.

The median age of participants was 27 years (range 18-44 years) (Table 1). 17 participants reported their sex as female (52%) and 16 as male (48%). 20 participants reported their ethnicity as White British (61%), 11 as any other white background (33%) and two as Asian or Asian British (6%).

**Table 1.** Baseline characteristics. Data are n (%) or median (range). Delayed R78C = 10 μg R78C at 0, 1, and 6 months. Delayed R78C+RH5.1 = 10 μg R78C and 10 μg RH5.1 at 0, 1, and 6 months. Monthly RH5.1 = 10 μg RH5.1 at 0, 1, and 2 months. Delayed, split R78C+RH5.1 = 10 μg R78C and 10 μg RH5.1 at 0, and 1 months, 10 μg R78C at 6 months, and 10 μg RH5.1 at 7 months.

|  | **Delayed R78C (n=8)** | **Delayed R78C+RH5.1 (n=8)** | **Monthly RH5.1 (n=8)** | **Delayed, split R78C+RH5.1 (n=9)** | **All groups (n=33)** |
|---|---|---|---|---|---|
| **Sex** |  |  |  |  |  |
| **Female** | 6 (75%) | 4 (50%) | 3 (38%) | 4 (44%) | 17 (52%) |
| **Male** | 2 (25%) | 4 (50%) | 5 (63%) | 5 (56%) | 16 (48%) |
| **Age (years)** | 30 (22-44) | 27 (18-42) | 25 (20-40) | 26 (21-43) | 27 (18-44) |
| **Ethnic origin** |  |  |  |  |  |
| **White British** | 7 (88%) | 4 (50%) | 4 (50%) | 5 (56%) | 20 (61%) |
| **Other white background** | 0 (0%) | 4 (50%) | 3 (38%) | 4 (44%) | 11 (33%) |
| **Asian or Asian British** | 1 (13%) | 0 (0%) | 1 (13%) | 0 (0%) | 2 (6%) |

Vaccinations were well-tolerated with no safety concerns. All participants, except the one who withdrew before the second vaccination, reported at least one local and one systemic AE (appendix p 30). Solicited AEs were generally mild to moderate in severity, with injection site pain the most common local solicited AE and fatigue the most common systemic solicited AE (Table 2, appendix pp 30-32). Most resolved within 72 hours post-vaccination and all resolved within 7 days, with the exception of one case of swelling as detailed below.

**Table 2.** Safety summary. Data are n (%) of participants reporting local and systemic solicited adverse events via electronic diary card in the 7 days following each vaccination. The maximum severity reported by each participant for each adverse events after each study vaccination is shown. V1 = first vaccination, V2 = second vaccination, V3 = third vaccination, V4 = fourth vaccination.

|  | **Delayed R78C** |  |  | **Delayed R78C+RH5.1** |  |  | **Monthly RH5.1** |  |  | **Delayed, split R78C+RH5.1** |  |  |  |
|  | **V1 (n=8)** | **V2 (n=8)** | **V3 (n=8)** | **V1 (n=8)** | **V2 (n=8)** | **V3 (n=8)** | **V1 (n=8)** | **V2 (n=8)** | **V3 (n=8)** | **V1 (n=9)** | **V2 (n=8)** | **V3 (n=8)** | **V4 (n=8)** |
|---|---|---|---|---|---|---|---|---|---|---|---|---|---|
| Pain at the injection site |  |  |  |  |  |  |  |  |  |  |  |  |  |
| Mild | 7 (88%) | 6 (75%) | 6 (75%) | 7 (88%) | 4 (50%) | 5 (63%) | 7 (88%) | 8 (100%) | 5 (63%) | 4 (44%) | 5 (63%) | 8 (100%) | 6 (75%) |
| Moderate | 0 | 1 (13%) | 2 (25%) | 0 | 3 (38%) | 3 (38%) | 0 | 0 | 2 (25%) | 1 (11%) | 2 (25%) | 0 | 1 (13%) |
| Severe | 0 | 0 | 0 | 0 | 0 | 0 | 0 | 0 | 0 | 0 | 0 | 0 | 0 |
| Warmth at the injection site |  |  |  |  |  |  |  |  |  |  |  |  |  |
| Mild | 2 (25%) | 4 (50%) | 5 (63%) | 1 (13%) | 3 (38%) | 5 (63%) | 1 (13%) | 3 (38%) | 5 (63%) | 2 (22%) | 3 (38%) | 3 (38%) | 4 (50%) |
| Moderate | 0 | 0 | 1 (13%) | 0 | 0 | 1 (13%) | 1 (13%) | 0 | 0 | 0 | 0 | 2 (25%) | 0 |
| Severe | 0 | 0 | 0 | 0 | 0 | 0 | 0 | 0 | 0 | 0 | 0 | 0 | 0 |
| Itch at the injection site |  |  |  |  |  |  |  |  |  |  |  |  |  |
| Mild | 1 (13%) | 3 (38%) | 2 (25%) | 1 (13%) | 2 (25%0 | 2 (25%) | 1 (13%) | 4 (50%) | 6 (75%) | 0 | 4 (50%) | 5 (63%) | 6 (75%) |
| Moderate | 0 | 1 (13%) | 0 | 0 | 1 (13%) | 1 (13%) | 0 | 0 | 1 (13%) | 0 | 0 | 1 (13%) | 0 |
| Severe | 0 | 0 | 0 | 0 | 0 | 0 | 0 | 0 | 0 | 0 | 0 | 0 | 0 |
| Redness at the injection site |  |  |  |  |  |  |  |  |  |  |  |  |  |
| Mild | 0 | 0 | 0 | 0 | 0 | 0 | 0 | 0 | 0 | 0 | 0 | 0 | 0 |
| Moderate | 0 | 0 | 0 | 0 | 0 | 0 | 0 | 0 | 1 (13%) | 0 | 0 | 1 (13%) | 0 |
| Severe | 0 | 0 | 0 | 0 | 0 | 0 | 0 | 0 | 0 | 0 | 0 | 1 (13%) | 0 |
| Malaise |  |  |  |  |  |  |  |  |  |  |  |  |  |
| Mild | 2 (25%) | 1 (13%) | 5 (63%) | 2 (25%) | 3 (38%) | 3 (38%) | 1 (13%) | 1 (13%) | 3 (38%) | 0 | 4 (50%) | 2 (25%) | 3 (38%) |
| Moderate | 1 (13%) | 2 (25%) | 1 (13%) | 0 | 2 (25%) | 3 (38%) | 0 | 0 | 0 | 0 | 2 (25%) | 3 (38%) | 1 (13%) |
| Severe | 0 | 0 | 1 (13%) | 0 | 0 | 0 | 0 | 0 | 0 | 0 | 0 | 0 | 0 |
| Nausea |  |  |  |  |  |  |  |  |  |  |  |  |  |
| Mild | 1 (13%) | 1 (13%) | 4 (50%) | 3 (38%) | 1 (13%) | 1 (13%) | 0 | 1 (13%) | 1 (13%) | 0 | 3 (38%) | 1 (13%) | 0 |
| Moderate | 0 | 1 (13%) | 1 (13%) | 0 | 1 (13%) | 0 | 0 | 1 (13%) | 0 | 0 | 0 | 1 (13%) | 0 |
| Severe | 0 | 0 | 0 | 0 | 0 | 1 (13%) | 0 | 0 | 0 | 0 | 0 | 0 | 0 |
| Fatigue |  |  |  |  |  |  |  |  |  |  |  |  |  |
| Mild | 3 (38%) | 4 (50%) | 4 (50%) | 4 (50%) | 6 (75%) | 5 (63%) | 1 (13%) | 3 (38%) | 5 (63%) | 2 (22%) | 3 (38%) | 2 (25%) | 4 (50%) |
| Moderate | 1 (13%) | 1 (13%) | 3 (38%) | 1 (13%) | 2 (25%) | 1 (13%) | 1 (13%) | 1 (13%) | 0 | 0 | 3 (38%) | 4 (50%) | 2 (25%) |
| Severe | 0 | 0 | 0 | 0 | 0 | 1 (13%) | 0 | 0 | 0 | 0 | 0 | 0 | 0 |
| Headache |  |  |  |  |  |  |  |  |  |  |  |  |  |
| Mild | 4 (50%) | 5 (63%) | 6 (75%) | 3 (38%) | 4 (50%) | 1 (13%) | 3 (38%) | 3 (38%) | 2 (25%) | 2 (22%) | 4 (50%) | 2 (25%) | 3 (38%) |
| Moderate | 1 (13%) | 2 (25%) | 0 | 0 | 1 (13%) | 2 (25%) | 0 | 1 (13%) | 1 (13%) | 0 | 1 (13%) | 2 (25%) | 1 (13%) |
| Severe | 0 | 0 | 2 (25%) | 0 | 0 | 0 | 0 | 0 | 0 | 0 | 0 | 0 | 0 |
| Myalgia |  |  |  |  |  |  |  |  |  |  |  |  |  |
| Mild | 1 (13%) | 2 (25%) | 4 (50%) | 2 (25%) | 5 (63%) | 1 (38%) | 1 (13%) | 1 (13%) | 2 (25%) | 0 | 5 (63%) | 6 (63%) | 1 (13%) |
| Moderate | 0 | 2 (25%) | 1 (13%) | 0 | 1 (13%) | 2 (25%) | 0 | 0 | 0 | 0 | 1 (13%) | 1 (13%) | 2 (25%) |
| Severe | 0 | 0 | 1 (13%) | 0 | 0 | 1 (13%) | 0 | 0 | 0 | 0 | 0 | 0 | 0 |
| Arthralgia |  |  |  |  |  |  |  |  |  |  |  |  |  |
| Mild | 0 | 3 (38%) | 3 (38%) | 2 (25%) | 2 (25%) | 4 (50%) | 0 | 0 | 0 | 0 | 2 (25%) | 3 (38%) | 1 (13%) |
| Moderate | 0 | 0 | 2 (25%) | 0 | 0 | 1 (13%) | 0 | 0 | 0 | 0 | 1 (13%) | 1 (13%) | 2 (25%) |
| Severe | 0 | 0 | 0 | 0 | 0 | 0 | 0 | 0 | 0 | 0 | 0 | 0 | 0 |
| Feverishness |  |  |  |  |  |  |  |  |  |  |  |  |  |
| Mild | 2 (25%) | 3 (38%) | 3 (38%) | 0 | 2 (25%) | 2 (25%) | 0 | 2 (25%) | 2 (25%) | 0 | 1 (13%) | 3 (38%) | 1 (13%) |
| Moderate | 0 | 0 | 0 | 0 | 2 (25%) | 4 (50%) | 0 | 0 | 1 (13%) | 0 | 3 (38%) | 2 (25%) | 3 (38%) |
| Severe | 0 | 0 | 2 (25%) | 0 | 0 | 0 | 0 | 0 | 0 | 0 | 0 | 1 (13%) | 0 |
| Fever |  |  |  |  |  |  |  |  |  |  |  |  |  |
| Mild | 0 | 0 | 0 | 0 | 0 | 1 (13%) | 0 | 0 | 0 | 0 | 1 (13%) | 1 (13%) | 1 (13%) |
| Moderate | 0 | 0 | 0 | 0 | 0 | 1 (13%) | 0 | 0 | 0 | 0 | 0 | 1 (13%) | 0 |
| Severe | 0 | 0 | 1 (13%) | 0 | 0 | 0 | 0 | 0 | 0 | 0 | 0 | 0 | 1 (13%) |

Five participants reported a total of 12 severe systemic solicited AEs post-third or -fourth vaccination, with three cases of subjective feverishness, two cases each of headache, myalgia, and fever, and one case each of fatigue, malaise and nausea reported. Two participants in the “Delayed R78C” group, one participant in the “Delayed R78C+RH5.1” group and one participant in the “Delayed, split R78C+RH5.1” group reported severe systemic symptoms 0-1 days post-third vaccination. One participant in the “Delayed, split R78C+RH5.1” group reported severe fever 1 day post-fourth vaccination in association with mild to moderate systemic symptoms. None of these systemic solicited AEs persisted at severe grade for more than 24 hours.

Two participants reported severe local AEs, one case each of vaccine site redness and swelling. One participant in the “Delayed, split R78C+RH5.1” group recorded severe redness (maximum diameter 200 mm) in the e-diary 1 day post-third vaccination which persisted at severe grade for 48 hours. All symptoms fully resolved within 7 days of follow-up. In addition, the participant who reported severe fever 1 day post-fourth vaccination was recorded as having swelling at the injection site which met the diameter criterion for severe swelling (120 x 150 mm) at the clinic visit on the same day. This was additionally reported as an unsolicited AE as the swelling persisted beyond 7 days post-vaccination. This participant also reported tenderness in the ipsilateral axilla at the same visit and a palpable, tender “pea sized” lymph node in the left axilla was recorded on examination. By 7 days post-vaccination, the injection site swelling had decreased in size to 45 mm, the lymph node remained palpable but was non-tender and the participant remained systemically well. The swelling completely resolved by 20 days post-vaccination and the lymph node was no longer palpable by 77 days post-vaccination.

The majority of participants reported at least one unsolicited AE, which were generally mild to moderate in severity (appendix pp 32-34). In addition to the participant with severe swelling at the injection site, two participants reported severe unsolicited AEs which were assessed as unrelated to vaccination. A participant in the “Delayed R78C” group presented with right foot cellulitis at 17 days post-first vaccination which resolved following incision and drainage performed as an outpatient and treatment with oral flucloxacillin. A participant in the “Delayed R78C+RH5.1” group reported severe subjective feverishness at 11 days post-third vaccination in association with “flu-like” symptoms and in the context of household contacts reporting similar symptoms; this participant’s symptoms fully resolved within three days.

All laboratory abnormalities were mild in severity, with the exception of four cases. The most common mild abnormalities were transiently elevated alanine aminotransferase (5 participants; 15%), decreased white cell count (4 participants; 12%) and decreased neutrophil count (4 participants; 12%), none of which required any intervention (appendix p 35). There were three participants with episodes of asymptomatic moderate to severe raised bilirubin. Two of these cases were in participants with known Gilbert’s syndrome diagnosed prior to enrolment (in the “Monthly RH5.1” and “Delayed, split R78C+RH5.1” groups) and one case was in a participant with suspected Gilbert’s syndrome but not diagnosed prior to enrolment (“Monthly RH5.1” group). In addition, there was one case of severe raised potassium (7.2 mmol/L) at third vaccination in one participant in the “Delayed, split R78C+RH5.1” group. This was considered a spurious result in the context of delayed sample analysis and in a healthy participant with no clinical reason for hyperkalaemia and normal potassium on repeat testing.

There were no AEs of special interest or serious adverse events during the course of the trial.

The magnitude of the serum anti-RH5.1, anti-CyRPA, anti-RIPR, and total anti-R+C+R (a cumulative measure of the responses to all three antigens) IgG response was measured over time by ELISA (Figure 2, appendix pp 36). All vaccination regimens were immunogenic and antigen-specific serum IgG peaked after the final vaccination with that antigen (appendix pp 37-38). Anti-RH5.1 serum IgG in the “Delayed RH5.1” group has previously been reported and is included in analyses for comparison.^22^ While there were no significant differences observed between groups at two-weeks after the final vaccination (FV+14), by six months after the final vaccination (FV+6mo) serum anti-RH5.1 IgG was significantly higher in the “Delayed, split R78C+RH5.1” than “Monthly RH5.1” group (Figure 2A). Similarly, the median R+C+R serum IgG was significantly higher at FV+6mo in participants receiving delayed third dose combination vaccination (“Delayed R78C+RH5.1” [39,815 AU] or “Delayed, split R78C+RH5.1” [69,038 AU]), as opposed to “Monthly RH5.1” vaccination alone (median: 4,326; Figure 2D, appendix p 36). Samples were not available from the comparator “Delayed RH5.1” participants for a FV+6mo comparison, but the median R+C+R serum IgG was significantly lower in these participants at V2+14 (12,458 AU) or V3+14 (46,297 AU) than with the combination regimens (V2+14: 37,698 and 51,771 AU, V3+14: 143,395 and 118,751 AU, for “Delayed R78C+RH5.1” and “Delayed, split R78C+RH5.1, respectively; Figure 2D, appendix p 36). No differences were observed in anti-CyRPA or anti-RIPR IgG responses between participants vaccinated with “Delayed R78C” alone or in either delayed combination with RH5.1 (Figure 2B-C) and there were also no significant differences in response to any antigen observed between combined and split third dose RH5.1+R78C regimens (Figure 2). In all assays, there was negligible background signal to antigens not included in participants’ respective vaccination regimens by ELISA (appendix p 38).

**Figure 2.**
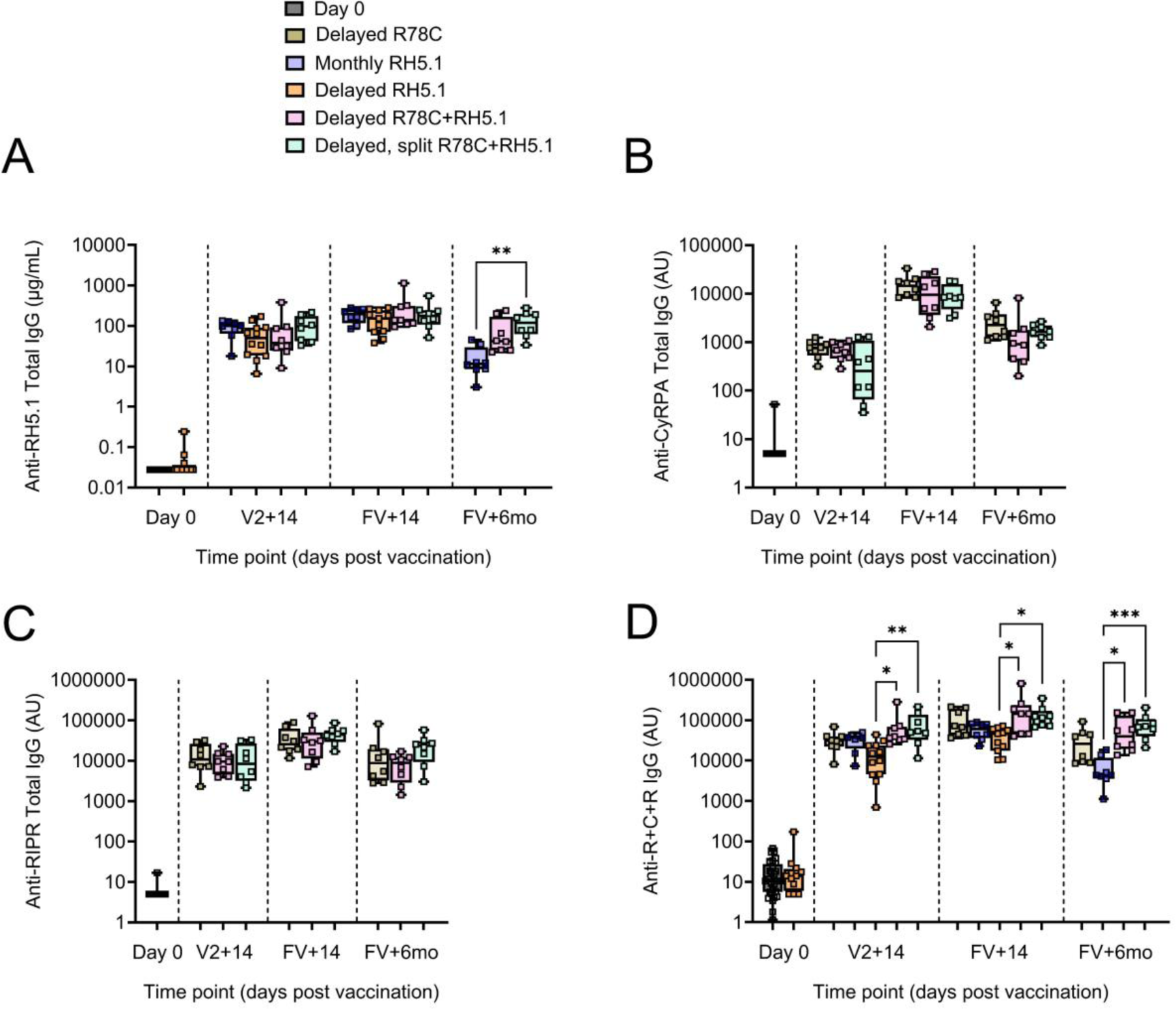
Individual and cumulative anti-RH5.1, anti-CyRPA, and anti-RIPR serum IgG antibody responses to vaccination with R78C and RH5.1 alone or in combination. Antigen-specific serum IgG was measured at pre-vaccination baseline (Day 0), 2 weeks after second vaccination (V2+14), 2 weeks after final (third) vaccination with each antigen (FV+14), and at approximately 6 months after final vaccination (FV+6mo) by standardised ELISA for anti-RH5.1 **(A)**, anti-CyRPA **(B)**, anti-RIPR **(C)**, and all three antigens combined in an “R+C+R” assay **(D)**. Previously published equivalent data were included from the “Delayed RH5.1” group from NCT06141057 where available **(A,D)**.^22^ Kruskal-Wallis tests were performed between groups for each antigen-specific antibody at each post-vaccination time point, with Dunn’s correction for multiple comparisons. These comparisons were as pre-defined in the Statistical Analysis Plan, with the exception of the V2+14 comparison which is post-hoc. In all graphs, baseline (Day 0) samples are combined from all groups and shown in grey, with the exception of the NCT06141057 baseline samples which are shown separately. In all graphs, each point represents a single sample. Boxes show median and interquartile ranges, with error bars indicating minimum and maximum values. Significant p values are annotated on the graph. *** p<0.001, ** p<0.01, * p<0.05. Full kinetics for anti-RH5.1, anti-CyRPA, and anti-RIPR are shown in the appendix (pp 37-38). Background anti-RH5.1, -RIPR or -CyRPA assay signal in groups not receiving the RH5.1 or R78C vaccine is shown for FV+14 in the appendix (p 39).

In addition to total IgG immunogenicity, we also investigated post-hoc the anti-RH5.1 response by isotype and subclass (appendix pp 39-40). Consistent with our previous reports,^23,24^ we observed a trend to higher anti-RH5.1 IgG4 with delayed third dose regimens, and conversely a significantly higher anti-RH5.1 IgM response with “Monthly RH5.1” as compared to delayed vaccination with RH5.1 alone or in combination. Likewise, we again detected significantly lower anti-RH5.1 IgG avidity with “Monthly RH5.1” as compared to any of the delayed regimens, as measured post-hoc by a sodium thiocyanate displacement ELISA).^17,23,25^

Serum samples were next tested for *in vitro* functional anti-parasitic activity via the GIA assay against 3D7 clone *P. falciparum* parasites at the GIA Reference Center, NIH, USA – again including samples from the “Delayed RH5.1” participants which were run in parallel.^22^ All baseline samples (pre-vaccination) showed negligible GIA (<20%) with large increases in overall GIA observed at FV+14 following vaccination with RH5.1/Matrix-M, R78C/Matrix-M, and R78C+RH5.1/Matrix-M (Figure 3A). All samples with greater than 20% GIA at 10 mg/mL (normalised starting concentration of purified IgG) were subsequently titrated using a 2-fold dilution series. Given no differences were observed between the antigen-specific serum IgG responses in the “Delayed R78C+RH5.1” and “Delayed, split R78C+RH.5.1” groups, as per the Statistical Analysis Plan these groups were combined for statistical analyses of GIA data (Figure 3; groups presented separately in post-hoc analysis in appendix pp 40-41). At 2·5 mg/mL total purified IgG, participants vaccinated with the combination “Delayed R78C+RH5.1” or “Delayed, split R78C+RH5.1” regimens showed significantly higher median GIA (51·4%) than those vaccinated with RH5.1 (“Monthly RH5.1”: 35·3%; “Delayed RH5.1”: 27·7%) or R78C alone (“Delayed R78C”: 25·7%; Figure 3A). Indeed, the combination vaccinations showed the highest GIA reported in malaria-naïve adults to date, with 6/16 (38%) participants exceeding the 60% threshold level of GIA associated with protection in non-human primate challenge studies.^18^ An ELISA analysis of the level of anti-R+C+R IgG present in the total purified IgG used in the GIA assay suggested similar “functional quality” across all groups (Figure 3B, appendix pp 40-41).

**Figure 3.**
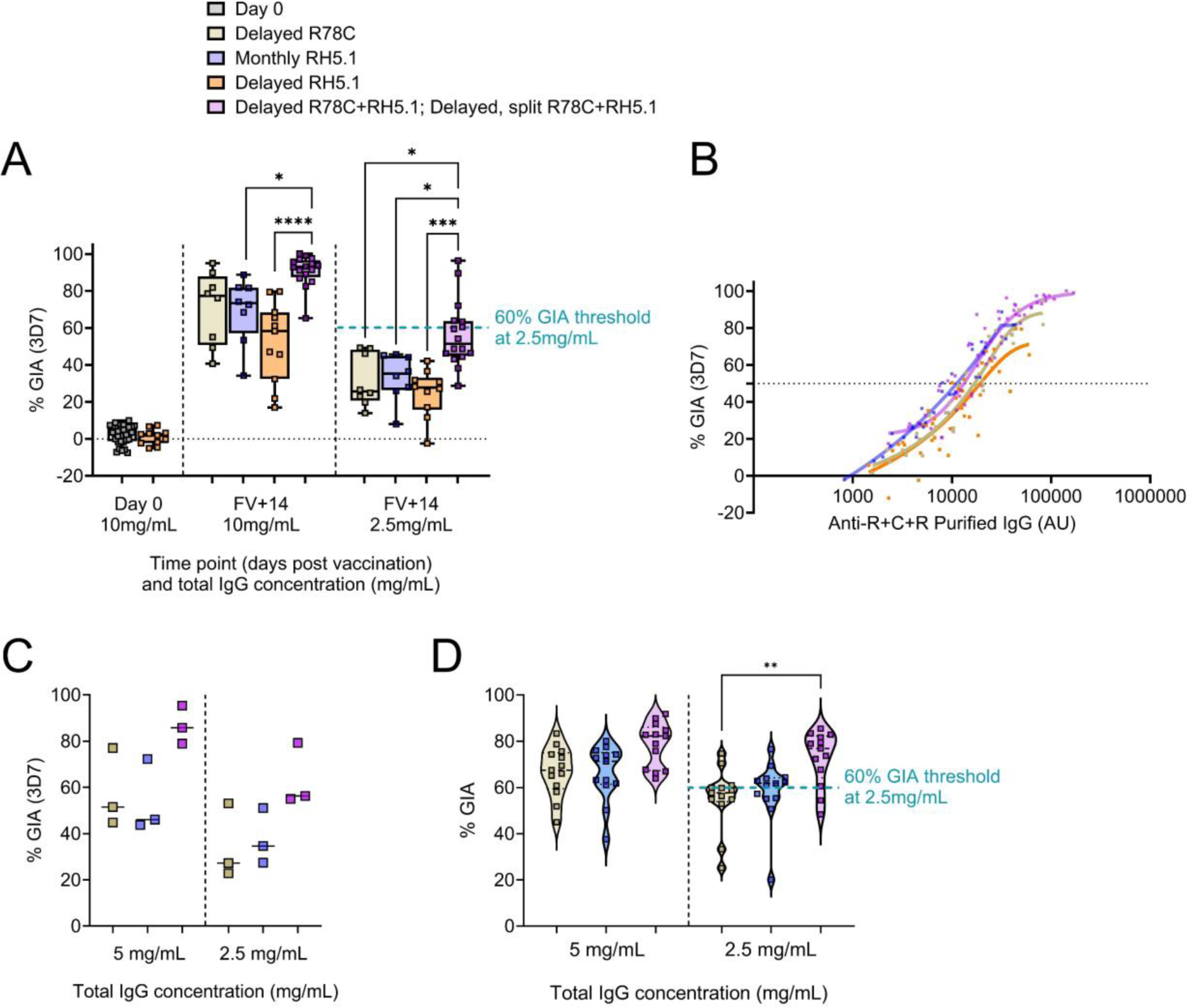
Functional parasite growth inhibition activity (GIA) induced by vaccination with R78C and RH5.1 alone or in combination. (**A**) *In vitro* GIA was analysed with total IgG purified from pre-vaccination baseline (Day 0) or two weeks after final vaccination (FV+14) serum. All samples were screened at 10 mg/mL IgG, followed by a titration to 5 mg/mL, 2·5 mg/mL, and 1·25 mg/mL IgG for samples with >20% GIA at the initial 10 mg/mL screen. Purified IgG from the “Delayed RH5.1” group in NCT06141057 were run in parallel in the GIA assay and are included for comparison.^22^ The “Delayed R78C+RH5.1” and “Delayed, split R78C+RH5.1” were combined for analysis as pre-defined in the Statistical Analysis Plan. Kruskal-Wallis tests were performed between groups at 10 mg/mL and 2·5 mg/mL total IgG concentration for the FV+14 time point, with Dunn’s correction for multiple comparisons, as per the Statistical Analysis Plan. A dotted lined indicates the 60% GIA threshold at 2·5 mg/mL total purified IgG associated with clinical protection in the *Aotus* model.^18^ Significant p values are annotated on the graph. **** p<0.0001, *** p<0.001, * p<0.05. Boxes show median and interquartile ranges, with error bars indicating minimum and maximum values. (**B**) The relationship between GIA data from the dilution series and the anti-R+C+R IgG response as measured by ELISA in the total purified IgG samples was used to determine the “functional quality” of the total vaccine-induced IgG response across all three antigens. Non-linear five-parameter regression curves (constrained to >0% and <100 % GIA) are shown for each group. The anti-R+C+R-specific polyclonal IgG response that gives 50% GIA (EC_50_) is indicated by the dotted line. In all graphs, each point represents a single sample. (**C**) *In vitro* GIA of pooled IgG at 4 weeks post-final vaccination (FV+28) from each of the “Delayed R78C” group, “Monthly RH5.1” group, and “Delayed R78C+RH5.1” group are shown at 5 mg/mL and 2·5 mg/mL total IgG against the 3D7 parasite clone. Each point represents the mean of three technical repeats and the solid lines represent the median of the three independent experiments for each group at each concentration. A dashed lined indicates the 60% GIA threshold at 2.5mg/mL total purified IgG associated with clinical protection in the *Aotus* model.^18^ Post-hoc Kruskal-Wallis tests were performed between groups at 2·5 mg/mL total IgG concentration, with Dunn’s correction for multiple comparisons, with no significant differences between groups. (**D**) *Ex vivo* GIA of the same three pools at 5 mg/mL and 2·5 mg/mL total IgG is shown against 13 clinical isolates from patients with presenting with *P. falciparum* malaria in Kédougou, Senegal. The median percent GIA (dashed lines) and the 25^th^ and 75^th^ quartiles (dotted lines) of the clinical isolates are shown within each violin plot. Post-hoc Kruskal-Wallis tests were performed between groups at 2·5 mg/mL total IgG concentration, with Dunn’s correction for multiple comparisons. Significant p values are annotated on the graph. ** p<0.01.

To assess the susceptibility of circulating *P. falciparum* malaria isolates to vaccine-induced polyclonal IgG, serum samples from 4 weeks post-final vaccination (FV+28) from participants in each of the “Delayed R78C”, “Monthly RH5.1” and “Delayed R78C+RH5.1” groups were pooled prior to total IgG purification. The total IgG from each group was tested against 3D7 clone parasites at 5 and 2·5 mg/mL using an *in vitro* GIA assay in Oxford. The same pooled total IgG from each group was then tested at 5 and 2·5 mg/mL against 13 *P. falciparum* clinical isolates collected from symptomatic patients in Kédougou, Senegal through passive case detection using a flow cytometry-based *ex vivo* GIA assay. In the “Delayed R78C+RH5.1” group, the median GIA at 2·5 mg/mL total IgG was 56·3% (range: 55·0-79·3%) in the *in vitro* assay and 76·9% (range: 48·4-85·5%) in the *ex vivo* assay. In the “Monthly RH5.1” group, the median GIA was 34·6% (range: 27·5-51·1%) and 61·8% (range: 20·1-76·6%), respectively. Finally, the median GIA was 27·3% (range: 22·8-53·1%) and 57·7% (range: 25·2-74·7%), respectively in the “Delayed R78C” group (Figure 3C-D, appendix p 41). *Ex vivo* GIA at 2·5 mg/mL was significantly higher in the “Delayed R78C+RH5.1” group in comparison to the “Delayed R78C” group, and trended higher than the “Monthly RH5.1” group. To assess genetic diversity of the parasites, RH5, RIPR and CyRPA genes were amplified from each clinical isolate, sequenced and compared to the 3D7 reference genome (appendix pp 41-42). The reference allele was in the minority for the RH5 and RIPR genes. For RH5, 8% (1/13) of the infections exclusively wild type and 15% (2/13) mixed wild-type and mutant. For RIPR, 23% (3/13) were exclusively wild-type infections and 8% (1/13) were mixed infections, however, no single nucleotide polymorphisms (SNPs) were identified within RIPR EFG-like domains 7-8. The remaining strains showed at least one SNP in the relevant antigen locus. In contrast, for CyRPA, the reference allele was present in all isolates, with 15% (2/13) mixed infections and the remainder exclusively wild-type infections.

We next assessed how serum IgGs targeting the RH5, CyRPA and RIPR antigens contribute to overall functional growth inhibition of *P. falciparum* parasites via a post-hoc “antigen-reversal” GIA assay. Serum samples taken at 28 days post-final vaccination (FV+28) were pooled for each group prior to IgG purification. For participants vaccinated with RH5.1/Matrix-M, inclusion of the RH5.1 protein in the GIA assay could completely reverse all GIA mediated by the pool of purified IgG (Figure 4A). For participants vaccinated with R78C/Matrix-M, partial reversal of the GIA was seen with RIPR or CyRPA alone, however, the addition of both CyRPA and RIPR proteins showed complete reversal of the GIA (Figure 4B), demonstrating that both RIPR EGF-like domains 7-8 and CyRPA contribute to R78C-induced GIA. Likewise, for participants vaccinated with R78C+RH5.1/Matrix-M, addition of RH5.1 or R78C alone each showed partial GIA reversal but addition of both RH5.1 and R78C proteins showed complete reversal (Figure 4C).

**Figure 4.**
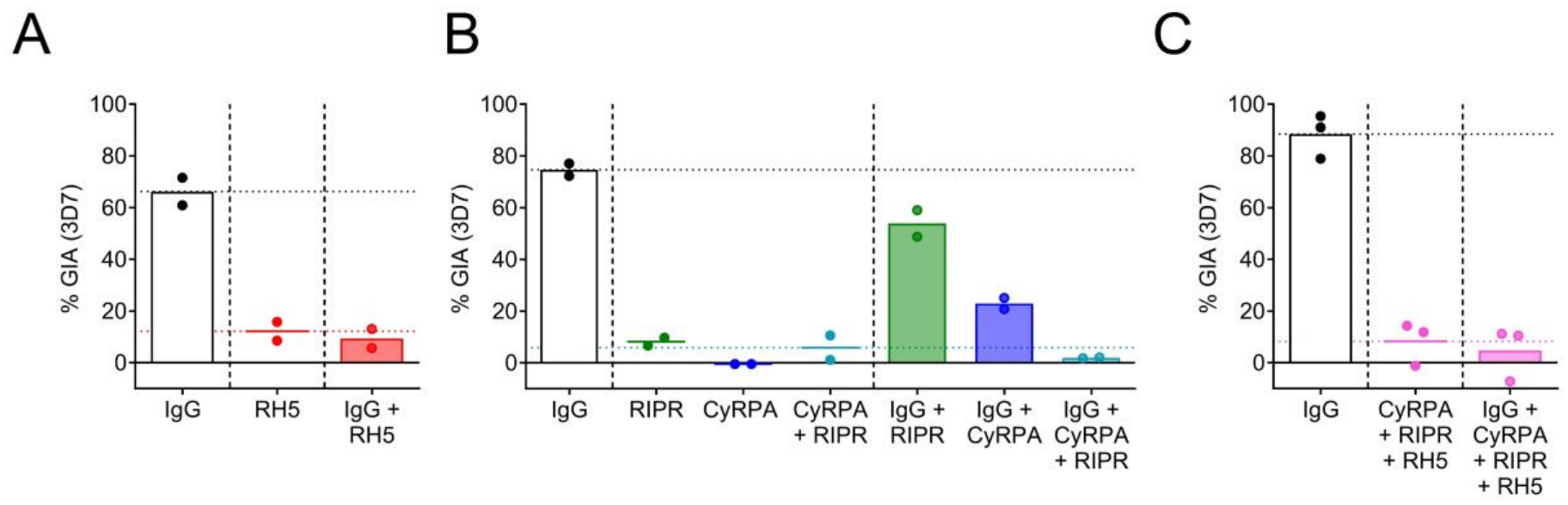
Parasite growth inhibition of pooled vaccinee IgG with the addition of RH5, CyRPA, and RIPR proteins. (**A**) **RH5.1:** GIA of pooled IgG from “Monthly RH5.1” group at 6 mg/mL; GIA of RH5 protein at 5 μM concentration; GIA of pooled IgG at 6mg/mL plus RH5 at 5 μM concentration. The black dotted line shows the GIA of the IgG alone and the coloured dotted line shows the GIA of RH5 protein alone. (**B**) **R78C:** GIA of pooled IgG from “Delayed R78C” group at 6 mg/mL; GIA of RIPR-Tail protein, CyRPA protein and CyRPA + RIPR-Tail proteins at 5 μM concentration each; GIA of pooled IgG at 6 mg/mL plus each protein antigen at 5 μM concentration. The black dotted line shows the GIA of the IgG alone and the coloured dotted line shows the GIA of RIPR-Tail + CyRPA proteins. (**C**) **R78C+RH5.1:** GIA of pooled IgG from “Delayed R78C+RH5.1” group at 5 mg/mL; GIA of RH5, R78C and RH5 + R78C proteins at 5 μM concentration each; GIA of pooled IgG at 5 mg/mL plus each protein antigen at 5 μM concentration. The black dotted line shows the GIA of the IgG alone and the coloured dotted line shows the GIA of RH5+R78C.

## Discussion

We have shown that R78C, given alone or in combination with RH5.1, with Matrix-M^®^ adjuvant has a favourable safety profile in healthy, malaria-naïve UK adults, consistent with previous trials of RH5.1/Matrix-M in malaria-naïve and malaria-exposed individuals.^19,22,25^ Ongoing Phase 1 and 2 trials continue to monitor the safety of R78C/Matrix-M, RH5.1/Matrix-M and R78C+RH5.1/Matrix-M.

For the first time, we report antigen-specific antibody responses to CyRPA and RIPR in humans following vaccination with R78C, with the GIA reversal assay demonstrating that both RIPR and CyRPA contribute to the overall R78C-induced GIA and that both RH5.1 and R78C contribute to the overall GIA in participants immunised with both vaccines. In addition, we report antigen-specific antibody responses to each of RH5, CyRPA and RIPR following combination vaccination with RH5.1 and R78C, with no obvious indication of immune interference when immunising with multiple antigens. Indeed, while no differences were observed between the “Delayed RH5.1+R78C” and “Delayed, split RH5.1+R78C” combination regimens in terms of antigen-specific IgG, both regimens induced higher levels of antibody on average as compared to vaccination with RH5.1 or R78C alone and as measured by the R+C+R ELISA. Consistent with this, *in vitro* GIA was also significantly higher in participants vaccinated with both R78C and RH5.1 compared to either vaccine alone.

High genetic diversity of target antigens has historically been a major barrier to blood-stage malaria vaccine development. Although the RH5-CyRPA-RIPR complex is essential and highly conserved, thus supporting these targets as leading blood-stage vaccine candidates, polymorphisms in these antigens have been reported in circulating *P. falciparum* strains.^26–28^ Early functional assessment of clinical trial samples using genetically diverse clinical isolates is, therefore, highly informative in the development of a strain transcendent blood-stage malaria vaccine. Encouragingly, in this study, *ex vivo* GIA performed using 13 samples from patients presenting with clinical malaria in 2026 in Kédougou, Senegal shows that serum IgG from participants vaccinated with R78C alone, RH5.1 alone and the combination of R78C+RH5.1 are each able to inhibit growth of currently circulating field isolates, both when antigen genetic sequence is the same as the 3D7 reference clone and when polymorphisms have been identified. This suggests that both RH5.1 and R78C may induce strain transcendent functional activity. Furthermore, the combination of R78C+RH5.1 gave significantly higher GIA than R78C alone and trended higher than RH5.1 alone across the 13 samples, consistent with the *in vitro* 3D7 GIA assay.

Our study had limitations. As this was a Phase 1a trial, we recruited small numbers of participants and the trial was not randomised or blinded. While we performed a limited number of statistical comparisons, we note the drawbacks inherent to small group sizes and the potential lack of power for between-group comparisons. Also relevant for comparison between groups, real-time out of specification results for Matrix-M^®^ adjuvant resulted in two vaccination pauses, most significantly affecting the “Delayed R78C” group whose third vaccinations were deferred by approximately three months. All participants in the “Delayed RH5.1” group and seven of eight participants in the “Delayed R78C+RH5.1” group received their vaccinations in a 0-1-6-month schedule, but participants in the “Delayed R78C” group received their vaccinations in a 0-1-9-month schedule, resulting in some variation between the “delayed” regimens in terms of interval between second and third vaccinations.

A delayed third dose regimen was chosen as the standard regimen for R78C/Matrix-M and R78C+RH5.1/Matrix-M based on data from previous trials with RH5.1 showing that vaccination in a delayed third dose regimen gives a more robust and durable antibody response^17,25^ and higher efficacy against clinical malaria^19^ compared to a monthly vaccination regimen. The GIA in participants vaccinated with R78C+RH5.1/Matrix-M is the highest reported in UK adults to date,^17,22,29^ representing the first time that GIA from malaria-naïve participants has exceeded the previously defined *Aotus* monkey threshold of protection of 60% GIA at 2·5 mg/mL total IgG,^18^ with six out of 16 (38%) participants who received both R78C and RH5.1 exceeding this threshold at 14 days post-final vaccination. We have previously demonstrated higher GIA in children vaccinated with RH5.1/Matrix-M living in a malaria endemic area compared to malaria-naïve adults^25^ and have shown that vaccination in the delayed third dose regimen gives significant protection against clinical malaria in children aged 5-17 months over six months post-third vaccination.^19^ Our data now show that the addition of R78C to the leading blood-stage malaria vaccine candidate RH5.1/Matrix-M results in higher levels of functional antibody, which may lead to increased protection against clinical malaria in malaria-exposed children compared to RH5.1/Matrix-M alone. Indeed, the delayed third dose RH5.1+R78C/Matrix-M combination vaccine candidate has now progressed to further trials, including a Phase 1b age de-escalation study in Tanzania with CHMI in adults (PACTR202407803870883) and a Phase 2a CHMI study in UK adults (ISRCTN20573724).

Moving beyond multi-antigen blood-stage malaria vaccination regimens, the leading longer-term strategy to improve *P. falciparum* malaria vaccine efficacy and durability in young African children is to combine the licensed pre-erythrocytic vaccines with the leading blood-stage vaccine candidates to provide a second line of defence when sporozoite immunity fails. Following the promising results from this trial, R78C and RH5.1 are now being combined with the licenced pre-erythrocytic vaccine, R21/Matrix-M, and are being tested together in a Phase 1b trial (NCT06958198) and a Phase 2b efficacy trial (NCT07183371) in Burkina Faso. These pivotal trials bridge to the 2^nd^ Generation Malaria Vaccine Consortium (MVC-2G), a European and Developing Countries Clinical Trials Partnership (EDCTP3)-funded five-year programme aiming to optimise the regimen, schedule and target age group for a next-generation, highly efficacious and durable multi-stage malaria vaccine, focusing on the leading combination of R78C and RH5.1 with R21/Matrix-M.

## Contributors

JS, SES, CMN, SJD, and AMM conceived the trial. AMM was the chief investigator, and SJD was the senior laboratory investigator. TWR, ECB, MB, NG, ME, ADSD, BGW, AD, CAR, FB, DPi, DQ, JKvH, JRB, MN, LGT, MNP, EA, CSK, KAH, AB, MN, MDBB, XW, LSLM, PTP, KH, BM, TW, ROP, CAL, KM, AKB contributed to the implementation of the study and data collection. JS, TWR, SES, CMN, SJD and AMM analysed the data. RSM, AJB, LAS, KS, AML, REC and JSC performed project management. BGW, LDWK, HD, DPu, RA, AS, CD, SBC, and KS assisted with vaccine manufacturing and adjuvant provision. JS, SES, CMN, SJD and AMM completed statistical analysis, interpreted data, contributed to writing the manuscript, and have accessed and verified the data. All authors had full access to all the data in the study and had final responsibility for the decision to submit for publication.

## Data sharing

Data associated with this study are present in the paper or appendix and are available upon reasonable request that should be directed to the corresponding author. Proposals will be reviewed and approved by the Sponsor, Chief Investigator, and collaborators. After approval of a proposal, data can be shared through a secure online platform after signing a data access agreement. Any shared data will be de-identified.

## Acknowledgments

We thank all the VAC089 trial participants, and the independent DSMC (Brian Angus, Becky Turner, Christopher Duncan, Ruth Payne and Tommy Rampling) for overseeing the trial. This work was funded in part by the European Union’s Horizon 2020 research and innovation programme under a grant agreement for OptiMalVax [733273]; the National Institute for Health and Care Research (NIHR) Oxford Biomedical Research Centre and NHS Blood & Transplant (NHSBT; who provided material); and by the UK Medical Research Council (MRC) [MR/V038427/1] – this UK-funded MRC award was carried out in the frame of the Global Health EDCTP3 Joint Undertaking. The views expressed are those of the authors and not necessarily those of the NIHR or the Department of Health and Social Care or NHSBT. This research was also supported in part by the Intramural Research Program of the National Institutes of Health (NIH). The contributions of the NIH author(s) are considered Works of the United States Government. The findings and conclusions presented in this paper are those of the author(s) and do not necessarily reflect the views of the NIH or the U.S. Department of Health and Human Services. The GIA work was supported by an Interagency Agreement (AID-GH-T-15-00001) between the US Agency for International Development (USAID) Malaria Vaccine Development Program (MVDP) and NIAID. This work was also supported in part by the USAID MVDP Innovations in Malaria Vaccine Development (IMV), awarded to PATH (7200AA20C00017), the findings and conclusions are those of the authors and do not necessarily represent the official position of USAID. The *ex vivo* field isolate GIA work was supported by National Institute of Allergy and Infectious Diseases (NIAID; R01AI168238), Tito’s, Fifth Generation, Inc., the Gates Foundation (INV-091139), the Ambrose Monell Foundation, The Lindsay Fellowship for Research in Africa, The Wilbur Downs Fellowship, The Yale Collaborative Action Project (Y-CAP). MN is supported by a YCCI fellowship through CTSA (UL1 TR001863) from the National Center for Advancing Translational Science (NCATS), and National Institute of Allergy and Infectious Diseases (NIAID; 1F31AI200042-01). KAH is supported by the National Institute of Allergy and Infectious Diseases F31 (NIAID; 1F31AI176818-01). CK, MNP, and LGT are GHES Fellows and supported by the Fogarty International Center at NIH through the Global Health Emerging Scholars Program under award number D43TW010540. CMN held a Wellcome Trust Sir Henry Wellcome Postdoctoral Fellowship [209200/Z/17/Z]. JS holds a UK MRC Clinical Research Training Fellowship [MR/Z505134/1].

