## Supplementary material for "Blood-stage malaria vaccine candidate R78C+RH5.1/Matrix-M in healthy UK adults; an open-label, non-randomised, first-in-human, single-centre, phase 1a trial"


### Supplementary Appendix

### Table of Contents



1. Contributions to the VAC089 Trial ... 5
   - 1.1. Acknowledgments ... 5
2. Methods ... 6
   - 2.1. VAC089 Inclusion and Exclusion Criteria ... 6
     - 2.1.1. Inclusion Criteria ... 6
     - 2.1.2. Exclusion Criteria ... 6
   - 2.2. Data Safety Monitoring Committee (DSMC) ... 7
   - 2.3. Safety Stopping/Holding Rules ... 8
     - 2.3.1. Group holding rules (applies to “Delayed R78C” and “Delayed R78C+RH5.1” groups) ... 8
     - 2.3.2. Individual stopping rules ... 10
     - 2.3.3. Sentinel Participant Holding rules ... 11
   - 2.4. Contraception and Pregnancy ... 11
   - 2.5. Adverse Event Causality and Grading ... 12
     - 2.5.1. Causality Assessment ... 12
     - 2.5.2. Grading ... 12
   - 2.6. VAC089 Study Objectives ... 13
     - 2.6.1. Primary Objectives ... 13
     - 2.6.2. Secondary Objectives ... 13
   - 2.7. Study Outcome Measures ... 13
     - 2.7.1. Primary Safety Outcome Measures ... 13
     - 2.7.2. Secondary Immunological Outcome Measures ... 13
   - 2.8. Vaccines ... 14
   - 2.9. Peripheral Blood Mononuclear Cell (PBMC), Plasma and Serum Preparation ... 14
   - 2.10. Human polyclonal IgG purification ... 15
   - 2.11. Protein purification ... 15

2.12. Blood sample collection from patients with clinical malaria ... 15

2.13. Immunological Analyses ... 16

2.13.1. RH5.1, CyRPA, and RIPR total IgG ELISAs ... 16

2.13.2. RH5.1 isotype and subclass ELISAs ... 16

2.13.3. RH5.1 IgG avidity ... 17

2.13.4. Assay of Growth Inhibition Activity (GIA) ... 17

2.13.5. Parasite genomic sequencing ... 18

3. Supplementary Figures and Tables ... 19

3.1. Table S1: Study Groups ... 19

3.2. Table S2: Schedule of Events for “Delayed R78C” and “Delayed R78C+RH5.1” Groups ... 20

3.3. Table S3: Schedule of Events for “Monthly RH5.1” Group ... 21

3.4. Table S4: Schedule of Events for “Delayed, split R78C+RH5.1” Group ... 22

3.5. Table S5: Guidelines for assessing the relationship of vaccine administration to an adverse event ... 24

3.6. Table S6: Participant eDiary adverse event severity grading criteria ... 24

3.7. Table S7: General severity grading criteria for AEs. ... 25

3.8. Table S8: Severity grading criteria for clinically significant abnormal physical observations. ... 25

3.9. Table S9: Severity grading criteria for local adverse events. ... 26

3.10. Table S10: Laboratory abnormality grading scale ... 27

3.11. Table S11: VAC089 Vaccination Timeline ... 28

3.12. Table S12: Adverse events by group. ... 30

3.13. Figure S1: Participant Reported Solicited Adverse Events ... 30

3.14. Figure S2: Clinic Recorded Solicited Adverse Events ... 31

3.15. Table S13: Unsolicited adverse events (AEs). ... 32

3.16. Table S14: Laboratory abnormalities ... 35

3.17. Table S15: Descriptive summary of R+C+R ELISA. ... 36

3.18. Figure S3: Anti-RH5.1, anti-CyRPA, and anti-RIPR serum IgG antibody responses to vaccination with R78C and RH5.1 alone or in combination, aligned by timing of final vaccination. ... 37

3.19. Figure S4: Anti-RH5.1, anti-CyRPA, and anti-RIPR serum IgG antibody responses 2 weeks after final vaccination with R78C and RH5.1 alone or in combination. ... 38

3.20. Figure S5: RH5-specific antibody subclass/isotype measurement. Anti-RH5.1 isotype, subclass, and IgG avidity responses following vaccination with RH5.1 alone or in combination with R78C. ... 39

3.21. Table S16: Descriptive summary of GIA at 2 weeks post-final vaccination. ... 40

3.22. Figure S6: Functional parasite growth inhibition activity (GIA) induced by vaccination with R78C and RH5.1 alone or in combination (post-hoc analysis). ... 40

3.23. Figure S7: *Ex vivo* GIA at 2·5 mg/mL total IgG by parasite isolate and group. ... 41

3.24. Table S17: Genomic sequencing of Senegalese field isolates. ... 41

### 1. Contributions to the VAC089 Trial

#### 1.1. Acknowledgments


The authors are grateful for the assistance of Cheryl Turner, Jack Quaddy, Hilary Vitkus, Wendy Crocker, Adrian Hill, Charlotte Hague, Jenny Bryant, Patries van der Vooren, Lana Strmecki, and Mariola Zaleska (University of Oxford); Sally Pelling-Deeves for arranging contracts (University of Oxford); Richard Tarrant, Helena Parracho, Robert Smith and Catherine Green (Clinical Biomanufacturing Facility, University of Oxford); Cecilia Carnrot and Jenny Reimer (Novavax); Ceri McKenna (Appledown); Robin Miller (USAID); Max Soegaard, Brent Frandsen, Wian de Jongh, Tanja Domeyer, and Jerzy Dorosz (ExpreS2ion Biotechnologies); Susan Marlow for providing Qualified Person (QP) services and regulatory expertise in support of the vaccine manufacturing activities undertaken as part of this research; and the independent DSMC for overseeing the trial (Brian Angus, Becky Turner, Christopher Duncan, Ruth Payne and Tommy Rampling); the research nurses at the Jenner Institute, University of Oxford (including Ian Poulton, Abigail Platt, Celia Mitton, Dina Pena Suarez. and Protus Lusweti) and all the participants in the VAC089 trial. We also thank the BIO-002 study team and participants whose data were included in this manuscript for comparative purposes.

### 2. Methods

#### 2.1. VAC089 Inclusion and Exclusion Criteria

##### 2.1.1. Inclusion Criteria

The participant must have satisfied all the following criteria to be eligible for the study:

- Healthy adult aged 18 to 45 years.
- Able and willing (in the Investigator’s opinion) to comply with all study requirements.
- Willing to allow the Investigators to discuss the volunteer’s medical history with their General Practitioner (GP).
- Participants of childbearing potential only: must practice continuous effective contraception until 3 months after the final study vaccination (see section 2.4).
- Agreement to refrain from blood donation for the duration of the study.
- Able and willing to provide written informed consent to participate in the trial.

##### 2.1.2. Exclusion Criteria

The participant could not enter the study if any of the following applied:

- History of clinical malaria (any species) or previous participation in any malaria vaccine trial or controlled human malaria infection trial.
- Travel to a clearly malaria endemic locality during the study period or within the preceding six months.
- Use of immunoglobulins or blood products (e.g. blood transfusion) in the last three months.
- Receipt of any vaccine in the 30 days preceding enrolment, or planned receipt of any other vaccine within 30 days following each study vaccination, with the exception of COVID-19 vaccines, which should not be received between 14 days before to 7 days after any study vaccination.
- Receipt of an investigational product in the 30 days preceding enrolment, or planned receipt during the study period.
- Concurrent involvement in another clinical trial involving an investigational product or planned involvement during the study period.
- Prior receipt of an investigational vaccine likely to impact on interpretation of the trial data, as assessed by the Investigator.

- Any confirmed or suspected immunosuppressive or immunodeficient state, including HIV infection; asplenia; recurrent, severe infections and chronic (more than 14 days) immunosuppressant medication within the past 6 months (inhaled and topical steroids are allowed).
- History of allergic disease or reactions likely to be exacerbated by any component of the vaccine.
- Any history of anaphylaxis reaction to vaccinations.
- Pregnancy, lactation or intention to become pregnant during the study.
- History of cancer (except basal cell carcinoma of the skin and cervical carcinoma in situ).
- History of serious psychiatric condition that may affect participation in the study.
- Any other serious chronic illness requiring hospital specialist supervision.
- Suspected or known current alcohol misuse as defined by an alcohol intake of greater than 25 standard UK units every week.
- Suspected or known injecting drug use in the 5 years preceding enrolment.
- Hepatitis B surface antigen (HBsAg) detected in serum.
- Seropositive for hepatitis C virus (antibodies to HCV) at screening (unless participant has taken part in a prior hepatitis C vaccine study with confirmed negative HCV antibodies prior to participation in that study, and negative HCV ribonucleic acid (RNA) PCR at screening for this study).
- Volunteers unable to be closely followed for social, geographic or psychological reasons.
- Any clinically significant abnormal finding on biochemistry or haematology blood tests, urinalysis or clinical examination. In the event of abnormal test results, confirmatory repeat tests will be requested.
- Any other significant disease, disorder, or finding which may significantly increase the risk to the participant because of participation in the study, affect the ability of the participant to participate in the study or impair interpretation of the study data.
- Inability of the study team to contact the volunteer’s GP to confirm medical history and safety to participate.

#### 2.2. Data Safety Monitoring Committee (DSMC)

The DSMC consisted of four independent clinicians and one independent statistician. The DSMC was independent and reviewed safety data throughout the study according to the DSMC Charter.

The specific role of the committee was as follows:

1. Formal review of the safety profile after 7 days of safety data were collected from all enrolled participants after each of the first two vaccinations of Groups 1 (“Delayed R78C”) and 2 (“Delayed R78C+RH5.1”).
2. If any SAE occurred which was deemed to be possibly, probably, or definitely related to the trial vaccine, an independent review would be carried out in real-time.
3. Unscheduled reviews would be performed on request of the study management committee.

From these reviews the DSMC made recommendations to the study investigators on whether there were any ethical or safety reasons why the trial should not continue. A summary of all AEs and SAEs to date were provided to the DSMC on request.

The outcome of each DSMC review was communicated directly to the study investigators and documentation of all reviews has been kept in the trial master file (TMF).

The Chair of the DSMC could also be contacted for advice if the Chief Investigator (CI) felt independent advice or review was required.

#### 2.3. Safety Stopping/Holding Rules

Safety holding rules were developed considering that this was a first-in-human study for R78C with Matrix-M® adjuvant and R78C+RH5.1 with Matrix-M® adjuvant.

##### 2.3.1. Group holding rules (applies to “Delayed R78C” and “Delayed R78C+RH5.1” groups)

If a holding rule was activated, then further vaccinations in the group would not occur until a safety review was conducted and it was deemed appropriate to restart dosing. The regulatory authority would be informed of the hold via substantial amendment and a request to restart dosing with pertinent data would be submitted as a further, subsequent substantial amendment. The safety review would consider:

- The relationship of the AE or SAE to the vaccine.
- The relationship of the AE or SAE to the vaccine dose, or other possible causes of the event.

- If appropriate, additional screening or laboratory testing for other participants to identify those who may develop similar symptoms, and alterations to the current Participant Information Sheet (PIS) are discussed.
- New, relevant safety information from ongoing research programmes on the various components of the vaccine (i.e. RH5.1, R78C or the Matrix-M® adjuvant).

The local ethics committee and adjuvant manufacturer (Novavax AB) would be notified if a holding rule was activated or released (a confidential Safety Data Exchange Agreement [SDEA] was in place). All vaccinated participants would be followed for safety until resolution or stabilisation (if determined to be chronic sequelae) of their AEs. Novavax AB would also be provided with SAE and pregnancy reports and any safety concerns causing a suspension.

The group holding rules were as follows:

- **Solicited local AEs:**
  - If 2 or more doses of a vaccine were followed by a grade 3 solicited local AE beginning within 48 hours after vaccination and persisting at grade 3 for > 72 hours.
- **Solicited systemic AEs:**
  - If 2 or more doses of a vaccine were followed by a grade 3 solicited systemic AE beginning within 48 hours after vaccination and persisting at grade 3 for > 48 hours.
- **Unsolicited AEs:**
  - If 2 or more participants developed a grade 3 unsolicited AE (including the same laboratory AE) that was considered possibly, probably or definitely related to vaccination.
  - However, if a study participant had a Grade 3 unsolicited (or laboratory) AE considered ‘possibly’ related to vaccination which persisted at Grade 3 for < 48 hours that, in the opinion of the Investigator, is of non-clinical significance and where a different cause was judged as likely, the event would not be counted as part of the group holding AEs.
- **An SAE considered possibly, probably or definitely related to vaccination occurred**

If any of the group holding rules were activated, then further vaccinations in any of the groups would not occur until a safety review by the DSMC, study Sponsor and the CI had been conducted and it was deemed appropriate to restart dosing, or dose de-escalate.

In addition to these pre-defined criteria, the study could be put on hold upon advice of the DSMC, CI, study Sponsor, regulatory authority or REC, for any single event or combination of events which, in their professional opinion, jeopardised the safety of the participants or the reliability of the data.

##### 2.3.2. Individual stopping rules

In addition to the above stated group holding rules, stopping rules for individual participants applied (i.e., indications to withdraw individuals from further vaccinations).

- **Local reactions:** Injection site ulceration, abscess or necrosis.
- **Laboratory AEs:**
  - The participant developed a grade 3 laboratory AE considered possibly, probably or definitely related within 168 hours (7 days) after vaccination and persisting continuously at grade 3 for >72 hours.
- **Solicited systemic AEs:**
  - The participant developed a grade 3 systemic solicited AE considered possibly, probably or definitely related within 48 hours after vaccination and persisting continuously at grade 3 for >72 hours.
- **Unsolicited AEs:**
  - The participant had a grade 3 AE, considered possibly, probably or definitely related to vaccination, persisting continuously at grade 3 for >72 hours.
  - The participant had an acute allergic reaction or anaphylactic shock following the administration of the vaccine investigational product.
- **An SAE considered possibly, probably or definitely related to vaccination occurs**

##### 2.3.3. Sentinel Participant Holding rules

Three sentinel participants from each of the “Delayed R78C” and “Delayed R78C+RH5.1” groups were inoculated at least 24 hours before the remaining participants were vaccinated. The remaining participants in the group were vaccinated as long as none of the group holding rules described in Section 2.3.1 were met.

If any of the criteria for solicited local AEs, solicited systemic AEs, unsolicited AEs or SAEs were met, and before a DSMC review was called, the DSMC would review the case and advise the CI and the Investigator if they should continue with vaccinations.

#### 2.4. Contraception and Pregnancy

Participants of childbearing potential were required to use an effective form of contraception as this was a Phase 1a study and there was no information about the effect of these vaccines on a foetus. These participants were required to use an effective form of contraception from enrolment until three months after the final study vaccination.

A participant of childbearing potential was defined as any participant who had experienced menarche and who was NOT:

- Surgically sterile (including hysterectomy, bilateral tubal ligation, or bilateral oophorectomy) *OR*
- Post-menopausal (defined as amenorrhea for at least 12 consecutive months without an alternative medical cause).

Acceptable forms of contraception were:

- Established use of oral, injected or implanted hormonal methods of contraception.
- Placement of an intrauterine device or intrauterine system.
- Male sterilisation if the vasectomised partner was the sole partner for the participant.
- True abstinence (as defined as refraining from any sexual relationships in which the participant may become pregnant), when this is in line with the preferred and usual lifestyle of the participant. Note periodic abstinence and withdrawal were not acceptable methods of contraception.

Barrier methods of contraception (e.g. condom or occlusive cap with spermicide) could be used in combination with any of the above forms of contraceptive but were not considered highly effective methods if used as the sole method of contraception.

Pregnancy, lactation or intention to become pregnant during the study was an exclusion criterion.

#### 2.5. Adverse Event Causality and Grading

##### 2.5.1. Causality Assessment

For every unsolicited AE, an assessment of the relationship of the event to the administration of the vaccine was undertaken by the CI or the CI-delegated clinician. An intervention-related AE refers to an AE for which there is a possible, probable or definite relationship to administration of a vaccine. An interpretation of the causal relationship of the intervention to the AE in question was made, based on the type of event; the relationship of the event to the time of vaccine administration; and the known biology of the vaccine therapy (**Table S5**).

Causality assessment took place during planned safety reviews, interim analyses (e.g. if a holding or stopping rule was activated) and at the final safety analysis. This excluded any SAEs, for which causality would be assigned by the reporting medically qualified Investigator (and reported to the Sponsor) within 24 hours of the Investigator becoming aware.

##### 2.5.2. Grading

Each AE recorded in the e-diary was graded by the participant according to the table for grading severity of AEs (see **Table S6**). Severity gradings may be reviewed and discussed with the participants at the clinic visits. Participants were instructed on how to self-assess the severity of these AEs.

The severity of clinical AEs was assessed by the Investigators according to the scales in **Table S7** to **S9**. Severity grading for laboratory AEs were dependent on the Oxford University Hospitals laboratory’s reference and were graded according to a scale adapted to the local normal ranges (**Table S10**). These ranges were based on FDA guidance relative to local laboratory reference ranges[1].

#### 2.6. VAC089 Study Objectives

##### 2.6.1. Primary Objectives

To assess the safety of R78C with Matrix-M® adjuvant and RH5.1 with Matrix-M adjuvant in healthy adult participants when given alone and in combination.

##### 2.6.2. Secondary Objectives

To assess the humoral immunogenicity of R78C with Matrix-M adjuvant and RH5.1 with Matrix-M adjuvant when administered to healthy participants alone and in combination.

#### 2.7. Study Outcome Measures

Outcome measures were evaluated at the time-points indicated in **Table S2** to **S4**.

##### 2.7.1. Primary Safety Outcome Measures

The specific endpoints for safety and reactogenicity were actively and passively collected data on adverse events. The following parameters were assessed:

- Occurrence of solicited local reactogenicity signs and symptoms for 7 days following each vaccination;
- Occurrence of solicited systemic reactogenicity signs and symptoms for 7 days following each vaccination;
- Occurrence of unsolicited adverse events for 28 days following the vaccination;
- Change from baseline for safety laboratory measures for 28 days following vaccination;
- Occurrence of serious adverse events during the whole study duration.

##### 2.7.2. Secondary Immunological Outcome Measures

Immunogenicity was assessed by a variety of immunological assays, with comparison before and after vaccination. The following measures were assessed:

- Serum ELISA response:
  - Quantitative antigen-specific IgG antibody levels over time – analysis of peak responses and longevity;
- *In vitro* GIA against 3D7 clone *P. falciparum* parasites using purified total IgG and a single-cycle pLDH readout assay

#### 2.8. Vaccines

The design, production, preclinical and Phase 1/2 testing of RH5.1 has been reported previously in detail.[2-7] Briefly, RH5.1 is a soluble protein immunogen based on the full-length *P. falciparum* reticulocyte-binding protein homologue 5 (RH5). The protein is produced by secretion from *Drosophila melanogaster* Schneider-2 cells. RH5.1 was developed at the University of Oxford and an initial batch, produced to Good Manufacturing Practice (GMP) by the Clinical Biomanufacturing Facility in Oxford,[3] was used in previously reported clinical trials VAC063 and VAC080.[5,6] Using the same established manufacturing processes, a second clinical batch of RH5.1 was filled in 2021 under GMP by a Contract Manufacturing Organisation based in the UK. This new batch of vaccine was used in the BIO-002 clinical trial reported elsewhere,[7] as well as the VAC089 Phase 1a trial reported here.

The design, production and preclinical testing of R78C has been previously reported.[8] In brief, R78C is a bivalent soluble recombinant protein vaccine that consists of a fusion of RIPR EGF-like domains 7 to 8 and CyRPA. A SpyTag sequence was included in the linker sequence between RIPR EGF(7-8) and CyRPA to allow future conjugation of this product to SpyCatcher-based vaccine platforms. In addition, a C-terminal C-tag was added to R78C for purification by affinity chromatography.[4] The vaccine immunogen was produced as a soluble secreted product from a *Drosophila* S2 stable polyclonal cell line, and then purified using the same methodology as previously reported for manufacture of RH5.1.[3] R78C was manufactured to GMP by GenIbet Biopharmaceuticals (Oeiras, Portugal) for clinical trial use, and then supplied to PCI Pharma Services, UK where the vaccine was labelled for investigational use only and released to trial.

Matrix-M® adjuvant was manufactured and supplied to clinical trial by Novavax AB (Uppsala, Sweden). It is a potent, saponin-based adjuvant and comprises of partially-purified extracts of the bark of the *Quillaja saponaria* Molina tree, phosphatidylcholine and cholesterol. Matrix-M adjuvant has demonstrated a favourable safety profile, as well as enhancement of cellular and humoral immune responses to a range of vaccine candidates and is licensed for human use in other malaria and Covid-19 vaccines.[9,10]

#### 2.9. Peripheral Blood Mononuclear Cell (PBMC), Plasma and Serum Preparation

Blood samples were collected into EDTA-treated vacutainer blood collection systems (Becton Dickinson, UK). PBMC were isolated and cryopreserved in foetal calf serum (FCS) containing 10 % dimethyl sulfoxide and stored at -150 °C within 6 hours as previously described.[11] Plasma samples were stored at -70 °C. For serum preparation, using untreated vacutainers, blood samples were stored at room temperature and then the clotted blood was centrifuged for 5 min (1000 *xg*). Serum was stored at -70 °C.

#### 2.10. Human polyclonal IgG purification

Serum samples from 28 days post-final vaccination from each participant in the “Delayed R78C”, “Delayed R78C+RH5.1” and “Monthly RH5.1” groups were pooled by group and purified using a 5 mL Protein G HP column (Cytiva) on an Äkta Pure FPLC system (Cytiva) as previously described.[12]

#### 2.11. Protein purification

Full length RH5 protein (RH5.1) and RIPR-Tail (EGF-like domains 5-10 and C-terminal domain, D717 – N1086) were produced in *Drosophila* S2 cells (ExpreS2ion Biotechnologies) as previously reported.[3,12] Full-length CyRPA was produced in HEK Expi293 cells (Thermo Fisher Scientific) as previously reported.[8] All sequences were based on the *P. falciparum* 3D7 clone reference sequence. Briefly, each expression construct included an N-terminal secretion sequence and a C-terminal C-tag. Cell culture supernatants were harvested by centrifugation and proteins purified by CaptureSelect C-tag affinity matrix (Thermo Fisher Scientific) on an ÄKTA Pure FPLC system (Cytiva). A further size exclusion chromatography (SEC) polishing step was performed on a HiLoad 16/60 Superdex 200 pg column (GE Healthcare) in 20 mM Tris, 150 mM NaCl, pH 7.4.

#### 2.12. Blood sample collection from patients with clinical malaria

Samples were collected in Kédougou, a region in the south east of Senegal with seasonal malaria transmission from June to December. The study protocol was approved by National Ethics Committee of Senegal (CNERS) (SEN19/36), the regulatory board of the Senegalese Ministry of Health, and the Institutional Review Board of the Yale School of Public Health (2000025417). Symptomatic patients with a positive malaria rapid diagnostic test (RDT) and/or microscopy, identified through passive case detection, were offered opportunity to enrol in the study and informed consent was obtained from study participants or their legal guardians. A total of 13 samples were collected from three healthcare centres, Dalaba ($N = 8$), Ndiormi ($N = 3$) and Bandafassi ($N = 2$), from July to August 2026. Up to 8 mL of venous blood was collected from each participant and transported to the research station for processing.

#### 2.13. Immunological Analyses

##### 2.13.1. RH5.1, CyRPA, and RIPR total IgG ELISAs

Total IgG ELISAs were performed against full-length RH5 protein (RH5.1), CyRPA, and or RIPR-Tail, using standardised methodology as previously described.[5,13,14] Antigen-specific serum IgG was measured at pre-vaccination baseline (Day 0), 2 weeks after second vaccination (V2+14), 2 weeks after final (third) vaccination with each antigen (FV+14), and at approximately 6 months after final vaccination (FV+6mo) by standardised ELISA. To note, for “Delayed, split R78C+RH5.1” participants, “FV” analyses used a different serum sample for the anti-RH5.1 and anti-RIPR/ anti-CyRPA reporting as the third RH5.1 and R78C vaccinations were administered at different times. An “R+C+R” ELISA was similarly performed by coating the ELISA plates with equimolar concentrations of RH5.1, CyRPA, and RIPR-Tail to report the cumulative response to all three antigens in a single read-out. The reciprocal of the test sample dilution giving an $OD_{405}$ of 1.0 in each standardised assay was used to assign an ELISA unit value of the standard. A standard curve and Gen5 ELISA software v3.17 (BioTek, UK) were used to convert the $OD_{405}$ of individual test samples into arbitrary units (AU). A subset of RIPR ELISAs were performed with full-length RIPR protein before a head-to-head comparison with RIPR-Tail protein confirmed no significant differences in AU output. All subsequent ELISAs were therefore performed with RIPR-Tail. For RH5.1, the responses in AU are reported in µg/mL following generation of a conversion factor by calibration-free concentration analysis as reported previously.[13]

##### 2.13.2. RH5.1 isotype and subclass ELISAs

Standardised ELISAs were similarly performed to quantify the magnitude of anti-RH5.1 IgG1, IgG3, IgG4, IgA and IgM responses as previously described.[7] IgG2 was not included based on historical data showing negligible responses to RH5.1 in healthy malaria-naïve adults.[15] The reciprocal of the internal control dilution giving an $OD_{405}$ of 1 was used to assign an AU value of the standard. Gen5 ELISA software v3.04 (BioTek) was used to convert the $OD_{405}$ of test samples into AU values by interpolating from the linear range of the standard curve fitted to a four-parameter logistic model. Any samples with an $OD_{405}$ below the linear range of the standard curve at the minimum dilution tested were assigned a minimum AU value according to the lower limit of quantification of the assay.

##### 2.13.3. RH5.1 IgG avidity

Anti-RH5.1 total IgG antibody avidity was assessed by sodium thiocyanate (NaSCN)-displacement ELISA as previously described.[7] The concentration of NaSCN required to reduce the $OD_{405}$ to 50% of that without NaSCN was used to report a measure of avidity ($IC_{50}$).

##### 2.13.4. Assay of Growth Inhibition Activity (GIA)

Standardised assays were performed by the GIA Reference Center, NIH, USA, using previously described methodology.[16] Researchers performing GIA assays were blinded to participant group allocation and timepoint. For each assay, in brief, protein G purified IgG samples were incubated with red blood cells (RBC) infected with synchronised *P. falciparum* 3D7 clone parasites in a final volume of 40 µL for 40 h at 37 °C, and the final parasitaemia in each well was quantified by biochemical determination of pLDH.[5,14,17] Purified total IgG was normalised to a starting concentration of 10 mg/mL for an initial screen on a single batch of RBC. All samples with greater than 15% GIA at 10 mg/mL were subsequently titrated using a 2-fold dilution series of: 10mg/mL, 5mg/mL (not shown), 2.5mg/mL, and 1.25mg/mL (not shown) purified IgG. The titration assays were performed three times on independent batches of RBCs. Within each assay, all samples were tested in technical triplicate.

The relationship between GIA data from the dilution series and the anti-R+C+R IgG response as measured by ELISA in the total purified IgG samples was used to assess the “functional quality” of the vaccine-induced IgG response to all antigens combined.

For pooled, purified serum total IgG samples and GIA-reversals, the experiments were carried out in Oxford using the above methods. A fixed concentration of total IgG (2·5, 5, or 6 mg/mL) was tested for GIA. In addition, purified full-length proteins or protein fragments (CyRPA, RIPR-tail, RH5.1 and R78C) were tested in the assay with the IgG at a concentration of 5 µM. Each protein was also tested in the absence of test IgG as a control. RBC for ongoing *P. falciparum* 3D7 culture were obtained through either in-house donation or via NHSBT. All human blood donations and purchases at the University of Oxford for use in the GIA assay are anonymised and covered under ethical approval from the Health Research Authority (REC reference 18/LO/0415, protocol number OVC002).

*Ex vivo* GIA using clinical isolates was performed as previously described.[18] Briefly, *P. falciparum* mono-infection was confirmed using microscopy and Pf/Pan and Pf/VOM RDTs. Parasites were seeded at 0·5-1% parasitaemia and co-incubated at ring stage with two concentrations of purified serum total IgG (5 and 2·5 mg/mL). Assays were monitored for parasite growth and re-invasion and were harvested after at least 95% of the parasites in the control well were re-invaded rings (no more than 5% of the parasites were uninvaded schizonts). Assays were washed and stained with SYBR Green nucleic acid stain and read by flow cytometry to determine the final parasitaemia in each well. Percent invasion was calculated relative to naïve IgG control.

##### 2.13.5. Parasite genomic sequencing

Amplicons for RH5, CyRPA and RIPR were generated as previously described.[18-20] Specific gene sequences were amplified by PCR using high fidelity polymerase. 3D7 genomic DNA was amplified for each target as a positive control and $ddH_2O$ was used as a negative control. Oxford Nanopore library prep was performed using Native Barcoding Kit (SQKNBD114.96), and sequencing library was loaded onto a MinION DNA flow cell (FLO-MIN114). Sequencing was performed on a MinION device for 72 hours. Super-high accuracy base calling was performed using Dorado 1.4.0. Basecalled sequences were aligned to the 3D7 reference genome and SNP calls and haplotype clustering were analysed using SeekDeep.[21]

### 3. Supplementary Figures and Tables

#### 3.1. Table S1: Study Groups

| **VAC089 study groups** | | | | | | | |
|---|---|---|---|---|---|---|---|
| **Group** | **Regimen** | **N** | **Month 0** | **Month 1** | **Month 2** | **Month 6** | **Month 7** |
| 1 | Delayed R78C | 8 | 10 µg R78C | 10 µg R78C | | 10 µg R78C | |
| 2 | Delayed R78C+ RH5.1 | 8 | 10 µg R78C + 10 µg RH5.1 | 10 µg R78C + 10 µg RH5.1 | | 10 µg R78C + 10 µg RH5.1 | |
| 3 | Monthly RH5.1 | 8 | 10 µg RH5.1 | 10 µg RH5.1 | 10 µg RH5.1 | | |
| 4 | Delayed, split R78C+ RH5.1 | 8 | 10 µg R78C + 10 µg RH5.1 | 10 µg R78C + 10 µg RH5.1 | | 10 µg R78C | 10 µg RH5.1 |
| **BIO-002 study group** | | | | | | | |
| **1** | Delayed RH5.1 | 12 | 10 µg RH5.1 | 10 µg RH5.1 | | 10 µg RH5.1 | |

All vaccinations were given with 50 µg Matrix-M® adjuvant

##### 3.2. Table S2: Schedule of Events for “Delayed R78C” and “Delayed R78C+RH5.1” Groups

| | S | V1 | | | | V2 | | | | | V3 | | | | | | | | |
|---|---|---|---|---|---|---|---|---|---|---|---|---|---|---|---|---|---|---|---|
| **Attendance number** | 1 | 2 | 3 | 4 | 5 | 6 | 7 | 8 | 9 | 10 | 11 | 12 | 13 | 14 | 15 | 16 | 17 | 18 | 19 |
| **Timeline (days)** | | 0 | 1 | 7 | 14 | 28 | 29 | 35 | 42 | 56 | 182 | 183 | 189 | 196 | 210 | 238 | 266 | 294 | 350 |
| Window | -90 | 0 | ±1 | -2/+4 | -3/+5 | -7/+14 | ±1 | -2/+4 | -3/+5 | -7/+14 | -7/+120 | ±1 | -2/+4 | -3/+5 | -7/+14 | ±14 | ±14 | ±14 | ±28 |
| Inclusion/Exclusion criteria | X | | | | | | | | | | | | | | | | | | |
| Informed consent | X | | | | | | | | | | | | | | | | | | |
| Physical observations* | X | X | X | X | X | X | X | X | X | X | X | X | X | X | X | (X) | (X) | (X) | (X) |
| Medical history/examination | X | (X) | (X) | (X) | (X) | (X) | (X) | (X) | (X) | (X) | (X) | (X) | (X) | (X) | (X) | (X) | (X) | (X) | (X) |
| Review contraindications | | X | | | | X | | | | | X | | | | | | | | |
| Review medications | | X | X | X | X | X | X | X | X | X | X | X | X | X | X | X | | | |
| Collect solicited AEs | | | X | X | | | X | X | | | | X | X | | | | | | |
| Collect unsolicited AEs | | | X | X | X | X | X | X | X | X | | X | X | X | X | | | | |
| Collect SAEs | | | X | X | X | X | X | X | X | X | X | X | X | X | X | X | X | X | X |
| Vaccination | | X | | | | X | | | | | X | | | | | | | | |
| E-diary card issued | | X | | | | X | | | | | X | | | | | | | | |
| E-diary card collected | | | | | | | | | | | | | | | X | | | | |
| Urinalysis | X | | | | | | | | | | | | | | | | | | |
| Urine β-hCG** | X | X | | | | X | | | | | X | | | | | | | | |
| Immunology plasma/PBMC (mL) | | 40 | | | | 30 | | | | 30 | | | 40 | 40 | 40 | | 30 | 30 | 30 |
| Immunology serum (mL) | | 30 | | | 30 | 30 | | | 30 | 30 | 30 | | 30 | 30 | 30 | 30 | 30 | 30 | 30 |
| Tempus tube (RNA) (mL) | | 3 | 3 | | | 3 | 3 | | | | 3 | 3 | | | | | | | |
| Haematology (mL)[#] | 2 | 2 | | 2 | 2 | 2 | | 2 | 2 | 2 | 2 | | 2 | 2 | 2 | | | | |
| Biochemistry (mL)[##] | 5 | 5 | | 5 | 5 | 5 | | 5 | 5 | 5 | 5 | | 5 | 5 | 5 | | | | |
| HIV, Hepatitis B, Hepatitis C serology (mL) | 5 | | | | | | | | | | | | | | | | | | |
| **Total Blood Volume (mL)^** | 12 | 80 | 3 | 7 | 37 | 70 | 3 | 7 | 37 | 67 | 40 | 3 | 77 | 77 | 77 | 30 | 60 | 60 | 60 |
| **Cumulative blood volume (mL)^** | 12 | 92 | 95 | 102 | 139 | 209 | 212 | 219 | 256 | 323 | 363 | 366 | 443 | 520 | 597 | 627 | 687 | 747 | 807 |

##### 3.3. Table S3: Schedule of Events for “Monthly RH5.1” Group

| | **S** | **V1** | | | | **V2** | | | | **V3** | | | | | | | | | Optional |
|---|---|---|---|---|---|---|---|---|---|---|---|---|---|---|---|---|---|---|---|
| **Attendance number** | 1 | 2 | 3 | 4 | 5 | 6 | 7 | 8 | 9 | 10 | 11 | 12 | 13 | 14 | 15 | 16 | 17 | 18 | (19) |
| **Timeline (days)** | | 0 | 1 | 7 | 14 | 28 | 29 | 35 | 42 | 56 | 57 | 63 | 70 | 84 | 140 | 168 | 224 | 420 | (600) |
| Window | -90 | 0 | ±1 | -2/+4 | -3/+5 | -7/+14 | ±1 | -2/+4 | -3/+5 | -7/+14 | ±1 | -2/+4 | -3/+5 | -7/+14 | ±14 | ±14 | ±28 | ±84 | (±168) |
| Inclusion/Exclusion criteria | X | | | | | | | | | | | | | | | | | | |
| Informed consent | X | | | | | | | | | | | | | | | | | | |
| Physical observations* | X | X | X | X | X | X | X | X | X | X | X | X | X | X | (X) | (X) | (X) | (X) | (X) |
| Medical history/examination | X | (X) | (X) | (X) | (X) | (X) | (X) | (X) | (X) | (X) | (X) | (X) | (X) | (X) | (X) | (X) | (X) | (X) | (X) |
| Review contraindications | | X | | | | X | | | | X | | | | | | | | | |
| Review medications | | X | X | X | X | X | X | X | X | X | X | X | X | X | | | | | |
| Collect solicited AEs | | | X | X | | | X | X | | | X | X | | | | | | | |
| Collect unsolicited AEs | | | X | X | X | X | X | X | X | X | X | X | X | X | | | | | |
| Collect SAEs | | | X | X | X | X | X | X | X | X | X | X | X | X | X | X | X | X | (X) |
| Vaccination | | X | | | | X | | | | X | | | | | | | | | |
| E-diary card issued | | X | | | | X | | | | X | | | | | | | | | |
| E-diary card collected | | | | | | | | | | | | | | X | | | | | |
| Urinalysis | X | | | | | | | | | | | | | | | | | | |
| Urine β-hCG** | X | X | | | | X | | | | X | | | | | | | | | |
| Immunology plasma/PBMC (mL) | | 40 | 16 | 16 | | 30 | 16 | 16 | | 30 | 16 | 40 | 40 | 40 | 30 | 30 | 30 | 30 | (30) |
| Immunology serum (mL) | | 30 | 4 | 4 | 30 | 30 | 4 | 4 | 30 | 30 | 4 | 30 | 30 | 30 | 30 | 30 | 30 | 30 | (30) |
| Tempus tube (RNA) (mL) | | 3 | 3 | | | 3 | 3 | | | 3 | 3 | | | | | | | | |
| Haematology (mL)[#] | 2 | 2 | | 2 | 2 | 2 | | 2 | 2 | 2 | | 2 | 2 | 2 | | | | | |
| Biochemistry (mL)[##] | 5 | 5 | | 5 | 5 | 5 | | 5 | 5 | 5 | | 5 | 5 | 5 | | | | | |
| HIV, Hepatitis B, Hepatitis C serology (mL) | 5 | | | | | | | | | | | | | | | | | | |
| **Total Blood Volume (mL)^** | 12 | 80 | 23 | 27 | 37 | 70 | 23 | 27 | 37 | 70 | 23 | 77 | 77 | 77 | 60 | 60 | 60 | 60 | (60) |
| **Cumulative blood volume (mL)^** | 12 | 92 | 115 | 142 | 179 | 249 | 272 | 299 | 336 | 406 | 429 | 506 | 583 | 660 | 720 | 780 | 840 | 900 | (960) |

#### 3.4. Table S4: Schedule of Events for “Delayed, split R78C+RH5.1” Group

| | S | V1 | | | | V2 | | | | | V3 | | | | V4 | | | | | | | | |
|---|---|---|---|---|---|---|---|---|---|---|---|---|---|---|---|---|---|---|---|---|---|---|---|
| **Attendance number** | 1 | 2 | 3 | 4 | 5 | 6 | 7 | 8 | 9 | 10 | 11 | 12 | 13 | 14 | 15 | 16 | 17 | 18 | 19 | 20 | 21 | 22 | 23 |
| **Timeline (days)** | | 0 | 1 | 7 | 14 | 28 | 29 | 35 | 42 | 56 | 182 | 183 | 189 | 196 | 210 | 211 | 217 | 224 | 238 | 266 | 294 | 322 | 378 |
| Window | -90 | 0 | ±1 | -2/+4 | -3/+5 | -7/+14 | ±1 | -2/+4 | -3/+5 | -7/+14 | -28/+14 | ±1 | -2/+4 | -3/+5 | -7/+14 | ±1 | -2/+4 | -3/+5 | -7/+14 | ±14 | ±14 | ±14 | ±28 |
| Inclusion/Exclusion criteria | X | | | | | | | | | | | | | | | | | | | | | | |
| Informed consent | X | | | | | | | | | | | | | | | | | | | | | | |
| Physical observations* | X | X | X | X | X | X | X | X | X | X | X | X | X | X | X | X | X | X | X | (X) | (X) | (X) | (X) |
| Medical history/examination | X | (X) | (X) | (X) | (X) | (X) | (X) | (X) | (X) | (X) | (X) | (X) | (X) | (X) | (X) | (X) | (X) | (X) | (X) | (X) | (X) | (X) | (X) |
| Review contraindications | | X | | | | X | | | | | X | | | | X | | | | | | | | |
| Review medications | | X | X | X | X | X | X | X | X | X | X | X | X | X | X | X | X | X | X | | | | |
| Collect solicited AEs | | | X | X | | | X | X | | | | X | X | | | X | X | | | | | | |
| Collect unsolicited AEs | | | X | X | X | X | X | X | X | X | | X | X | X | | X | X | X | X | | | | |
| Collect SAEs | | | X | X | X | X | X | X | X | X | X | X | X | X | X | X | X | X | X | X | X | X | X |
| Vaccination | | X | | | | X | | | | | X | | | | X | | | | | | | | |
| E-diary card issued | | X | | | | X | | | | | X | | | | X | | | | | | | | |
| E-diary card collected | | | | | | | | | | | | | | | | | | | X | | | | |
| Urinalysis | X | | | | | | | | | | | | | | | | | | | | | | |
| Urine β-hCG** | X | X | | | | X | | | | | X | | | | X | | | | | | | | |
| Immunology plasma/PBMC (mL) | | 40 | | | | 30 | | | | 30 | | | 40 | 40 | 40 | | 40 | 40 | 40 | | 30 | 30 | 30 |
| Immunology serum (mL) | | 30 | | | 30 | 30 | | | 30 | 30 | 30 | | 30 | 30 | 30 | | 30 | 30 | 30 | 30 | 30 | 30 | 30 |
| Tempus tube (RNA) (mL) | | 3 | 3 | | | 3 | 3 | | | | 3 | 3 | | | 3 | 3 | | | | | | | |
| Haematology (mL)[#] | 2 | 2 | | 2 | 2 | 2 | | 2 | 2 | 2 | 2 | | 2 | 2 | 2 | | 2 | 2 | 2 | | | | |
| Biochemistry (mL)[##] | 5 | 5 | | 5 | 5 | 5 | | 5 | 5 | 5 | 5 | | 5 | 5 | 5 | | 5 | 5 | 5 | | | | |
| HIV, Hepatitis B, Hepatitis C serology (mL) | 5 | | | | | | | | | | | | | | | | | | | | | | |

| | | | | | | | | | | | | | | | | | | | | | | | |
|---|---|---|---|---|---|---|---|---|---|---|---|---|---|---|---|---|---|---|---|---|---|---|---|
| **Total Blood Volume (mL)^** | 12 | 80 | 3 | 7 | 37 | 70 | 3 | 7 | 37 | 67 | 40 | 3 | 77 | 77 | 77 | 3 | 77 | 77 | 77 | 30 | 60 | 60 | 60 |
| **Cumulative blood volume (mL)^** | 12 | 92 | 95 | 102 | 139 | 209 | 212 | 219 | 256 | 323 | 363 | 366 | 443 | 520 | 597 | 600 | 677 | 754 | 831 | 861 | 921 | 981 | 1041 |

***S** = screening visit; **V =** vaccination visit; **(X)** = If considered necessary, emphasising any acute complaints. ***Physical observations will include blood pressure, heart rate and temperature, plus height and weight at screening only. ******For participant of childbearing potential only. **#** Haematology comprises of full blood count. **##** Biochemistry will include sodium, potassium, urea, creatinine, albumin, liver function tests. ^Blood volumes as given in the table are maximal volumes and smaller blood volumes may be taken at any visit, at the discretion of the investigator, with the exception of additional blood volume that may be required for any additional tests that may be performed if deemed clinically necessary. Window periods shown are measured from time of previous study vaccination, excluding the screening visit which is measured from Vaccination 1.*

#### 3.5. Table S5: Guidelines for assessing the relationship of vaccine administration to an adverse event

| | | |
|---|---|---|
| 0 | **No Relationship** | No temporal relationship to study product ***and***<br>Alternate aetiology (clinical state, environmental or other interventions); ***and***<br>Does not follow known pattern of response to study product. |
| 1 | **Unlikely** | Unlikely temporal relationship to study product ***and***<br>Alternate aetiology likely (clinical state, environmental or other interventions) ***and***<br>Does not follow known typical or plausible pattern of response to study product. |
| 2 | **Possible** | Reasonable temporal relationship to study product; ***or***<br>Event not readily produced by clinical state, environmental or other interventions; ***or***<br>Similar pattern of response to that seen with other vaccines. |
| 3 | **Probable** | Reasonable temporal relationship to study product; ***and***<br>Event not readily produced by clinical state, environment, or other interventions ***or***<br>Known pattern of response seen with other vaccines. |
| 4 | **Definite** | Reasonable temporal relationship to study product; ***and***<br>Event not readily produced by clinical state, environment, or other interventions; ***and***<br>Known pattern of response seen with other vaccines. |

#### 3.6. Table S6: Participant eDiary adverse event severity grading criteria

| Grade | Severity |
|---|---|
| GRADE 0 | None: Symptom not experienced. |
| GRADE 1 | Mild: Short-lived or mild symptoms; medication may be required. No limitation to your usual activity. |
| GRADE 2 | Moderate: Mild to moderate limitation in your usual activity. Medication may be required. |
| GRADE 3 | Severe: Considerable limitation in activity. Medication or medical attention required |

##### 3.7. Table S7: General severity grading criteria for AEs.

| Grade | Severity |
| --- | --- |
| GRADE 0 | None |
| GRADE 1 | Mild: Transient or mild discomfort (< 48 hours); no medical intervention/therapy required |
| GRADE 2 | Moderate: Mild to moderate limitation in activity – some assistance may be needed; no or minimal medical intervention/therapy required |
| GRADE 3 | Severe: Marked limitation in activity, some assistance usually required; may require medical intervention/therapy |

##### 3.8. Table S8: Severity grading criteria for clinically significant abnormal physical observations.

| Physical Observations | Grade 1 | Grade 2 | Grade 3 |
| --- | --- | --- | --- |
| Tachycardia – beats per min* | 101-115 | 116-130 | >130 |
| Hypotension (systolic) mm Hg | 85-89 | 80-84 | <80 |
| Hypertension (systolic) mm Hg** | 141-159 | 160-179 | >180 |
| Hypertension (diastolic) mm Hg** | 91-99 | 100-109 | >110 |
| Fever °C | 37·6 – 38·0 | >38·0 | >39·0 |

*All observations should be measured at rest. *Only applies when resting heart rate is between 60 and 100 beats per minute. Use clinical judgement when characterising bradycardia in some healthy participant populations (e.g. conditioned athletes). **Systolic or diastolic hypertension may only be confirmed as clinically significant (and therefore an AE) if persistently present when observations are repeated (i.e. isolated measurements of hypertension are not clinically significant).*

#### 3.9. Table S9: Severity grading criteria for local adverse events.

| Adverse Event | Grade | Intensity |
| --- | --- | --- |
| Pain at injection site | 1 | Pain that is easily tolerated |
| | 2 | Pain that interferes with daily activity |
| | 3 | Pain that prevents daily activity |
| Erythema at injection site* | 1 | >3 - ≤50 mm |
| | 2 | >50 - ≤100 mm |
| | 3 | >100 mm |
| Swelling at injection site* | 1 | >3 - ≤20 mm |
| | 2 | >20 - ≤50 mm |
| | 3 | >50 mm |
| Ulceration/ necrosis of skin at injection site | 3 | Any |

**Erythema or swelling ≤3mm is an expected consequence of skin puncture and will therefore not be considered an adverse event.*

#### 3.10. Table S10: Laboratory abnormality grading scale

| **(Ox) Routine Haematology** | | | **Lab Range** | **Grade 0** | **Grade 1** | **Grade 2** | **Grade 3** |
| --- | --- | --- | --- | --- | --- | --- | --- |
| Haemoglobin | **Male** | g/l | 130 - 170 | 126 - 170 | 115 - 125 | 100 - 114 | <100 |
| | **Female** | | 120 - 150 | 114 - 150 | 105 - 113 | 90 - 104 | <90 |
| White Blood Cells | **Elevated** | x109/l | 4.00 - 11.00 | 3.51 - 11.49 | 11.50 - 15.00 | 15.01 - 20.00 | >20 |
| | **Low** | | | | 2.50 - 3.50 | 1.50 - 2.49 | <1.50 |
| Platelets | | x109/l | 150 - 400 | 136 - 400 | 125 - 135 | 100 - 124 | <100 |
| Neutrophils | | x109/l | 2.0 - 7.0 | 1.5 - 7.0 | 1.00 - 1.49 | 0.50 - 0.99 | <0.50 |
| Lymphocytes | | x109/l | 1.0 - 4.0 | 1.0 - 4.0 | 0.75 - 0.99 | 0.50 - 0.74 | <0.50 |
| Eosinophils | | x109/l | 0.0 - 0.5 | 0.0 - 0.64 | 0.65 - 1.50 | 1.51 - 5.00 | >5.00 |

| **Routine Biochemistry** | | | **Lab Range** | **Grade 0** | **Grade 1** | **Grade 2** | **Grade 3** |
| --- | --- | --- | --- | --- | --- | --- | --- |
| Sodium | **Elevated** | mmol/l | 135 - 145 | 135 - 146 | 147 - 148 | 149 - 150 | >150 |
| | **Low** | | | | 132 - 134 | 130 - 131 | <130 |
| Potassium | **Elevated** | mmol/l | 3.5 - 5.0 | 3.4 - 5.0 | 5.1 - 5.2 | 5.3 - 5.4 | >5.4 |
| | **Low** | | | | 3.2 - 3.3 | 3.0 - 3.1 | <3.0 |
| Urea | | mmol/l | 2.5 - 7.4 | 2.5 - 8.1 | 8.2 - 8.9 | 9.0 - 11.0 | >11.0 |
| | | | | | 1.1-1.5*ULN | >1.5-3.0*ULN | >3.0*ULN |
| Creatinine | | µmol/l | 49 - 104 | 49 - 113 | 114 -156 | 157 - 312 | >312 |
| | | | | | 1.3-1.5*ULN | >1.5-2.0*ULN | >2.0*ULN |
| Bilirubin | **Normal LFT** | µmol/l | 0 - 21 | 0 - 26 | 27 - 31 | 32-42 | >42 |
| | | | | | 1.1-1.25*ULN | >1.25-1.5*ULN | >1.5-1.75*ULN |
| Bilirubin | **Abormal LFT** | µmol/l | 0 - 21 | 0 - 22 | 23 - 26 | 27 - 31 | >31 |
| *When accompanied by any increase in LFT* | | | | | | | |
| | | | | | 1.25 - 2.5*ULN | >2.5 - 5.0*ULN | >5.0*ULN |
| ALT | | IU/l | 10 - 45 | 10 - 55 | *56 - 112* | *113 - 225* | *>225* |
| | | | | | 1.1 - 2.0*ULN | >2.0 - 3.0*ULN | >3.0*ULN |
| Alk Phosphatase | | IU/l | 30 - 130 | 30 - 142 | *143 - 260* | *261 - 390* | *>390* |
| Albumin | | g/l | 32 - 50 | 32 - 50 | 28 - 31 | 25 - 27 | <25 |

#### 3.11. Table S1: VAC089 Vaccination Timeline

| | | Feb-23 | Mar-23 | Apr-23 | May-23 | | Jun-23 | Jul-23 | Aug-23 | Sep-23 | Oct-23 | Nov-23 | Dec-23 | Jan-24 | Feb-24 | Mar-24 | Apr-24 | May-24 | Jun-24 | Jul-24 | Aug-24 | Sep-24 |
|---|---|---|---|---|---|---|---|---|---|---|---|---|---|---|---|---|---|---|---|---|---|---|
| Vaccination pause | | | | | | | 28/06-16/10/23 | | | | | | | | | | | | | 31/07-27/08/24 | | |
| Delayed R78C | G1 P1 | V1: D0<br>01/02/23 | V2: D28<br>01/03/23 | | | | | | | | V3: D260<br>19/10/23 | | | | | | | | | | | |
| | G1 P2 | V1: D0<br>06/02/23 | V2: D28<br>06/03/23 | | | | | | | | V3: D259<br>23/10/23 | | | | | | | | | | | |
| | G1 P3 | V1: D0<br>08/02/23 | V2: D26<br>06/03/23 | | | | | | | | V3: D251<br>17/10/23 | | | | | | | | | | | |
| | G1 P4 | V1: D0<br>10/02/23 | V2: D27<br>09/03/23 | | | | | | | | | V3: D270<br>07/11/23 | | | | | | | | | | |
| | G1 P5 | V1: D0<br>10/02/23 | V2: D27<br>09/03/23 | | | | | | | | | V3: D291<br>28/11/23 | | | | | | | | | | |
| | G1 P6 | V1: D0<br>14/02/23 | V2: D28<br>14/03/23 | | | | | | | | | V3: D267<br>08/11/23 | | | | | | | | | | |
| | G1 P7 | V1: D0<br>22/02/23 | V2: D27<br>21/03/23 | | | | | | | | | V3: D279<br>28/11/23 | | | | | | | | | | |
| | G1 P8 | V1: D0<br>22/02/23 | V2: D28<br>22/03/23 | | | | | | | | | V3: D264<br>13/11/23 | | | | | | | | | | |
| Delayed R78C+RH5.1 | G2 P1 | | | V1: D0<br>11/04/23 | V1: D30<br>11/05/23 | | | | | | | V3: D224<br>21/11/23 | | | | | | | | | | |
| | G2 P2 | | | V1: D0<br>17/04/23 | V2: D28<br>15/05/23 | | | | | | V3: D183<br>17/10/23 | | | | | | | | | | | |
| | G2 P3 | | | V1: D0<br>17/04/23 | V2: D31<br>18/05/23 | | | | | | V3: D185<br>19/10/23 | | | | | | | | | | | |
| | G2 P4 | | | V1: D0<br>19/04/23 | V2: D34<br>23/05/23 | | | | | | | V3: D196<br>01/11/23 | | | | | | | | | | |
| | G2 P5 | | | V1: D0<br>20/04/23 | | | V2: D42<br>01/06/23 | | | | | V3: D202<br>08/11/23 | | | | | | | | | | |
| | G2 P6 | | | V1: D0<br>25/04/23 | V2: D28<br>23/05/23 | | | | | | | V3: D190<br>01/11/23 | | | | | | | | | | |
| | G2 P7 | | | V1: D0<br>26/04/23 | V2: D28<br>24/05/23 | | | | | | V3: D182<br>25/10/23 | | | | | | | | | | | |
| | G2 P8 | | | V1: D0<br>10/05/23 | V2: D26<br>05/06/23 | | | | | | | V3: D187<br>13/11/23 | | | | | | | | | | |
| Monthly RH5.1 | G3 P1 | | | | V1: D0<br>03/05/23 | V2: D28<br>31/05/23 | V3: D55<br>27/06/23 | | | | | | | | | | | | | | | |
| | G3 P2 | | | | | | | | | | | V1: D0<br>28/11/23 | | V2: D42<br>09/01/24 | V3: D70<br>06/02/24 | | | | | | | |
| | G3 P3 | | | | | | | | | | | | | V1: D0<br>15/01/24 | V2: D35<br>19/02/24 | V3: D63<br>18/03/24 | | | | | | |
| | G3 P4 | | | | | | | | | | | | | V1: D0<br>15/01/24 | V2: D28<br>12/02/24 | V3: D56<br>11/03/24 | | | | | | |
| | G3 P5 | | | | | | | | | | | | | V1: D0<br>17/01/24 | V2: D28<br>14/02/24 | V3: D56<br>13/03/24 | | | | | | |
| | G3 P6 | | | | | | | | | | | | | V1: D0<br>25/01/24 | V2: D28<br>22/02/24 | | V3: D70<br>04/04/24 | | | | | |
| | | | | | | | | | | | | | | V1: D0 | V2: D27 | V3: D56 | | | | | | |

| | | | | | | | | | | | | | | | | | | | | | | |
|---|---|---|---|---|---|---|---|---|---|---|---|---|---|---|---|---|---|---|---|---|---|---|
| | G3 P7 | | | | | | | | | | | | | 25/01/24 | 21/02/24 | 21/03/24 | | | | | | |
| | G3 P8 | | | | | | | | | | | | | V1: D0<br>25/01/24 | V2: D28<br>22/02/24 | V3: D56<br>21/03/24 | | | | | | |
| Delayed, split R78C+RH5.1 | G4 P1 | | | | V1: D0<br>30/05/23 | | V2: D28<br>27/06/23 | | | | | | V3: D223<br>04/12/23 | V4: D223<br>08/01/24 | | | | | | | | |
| | G4 P2 | | | | V1: D0<br>31/05/23 | | V2: D27<br>27/06/23 | | | | | | V3: D230<br>05/12/23 | V4: D230<br>16/01/24 | | | | | | | | |
| | G4 P3 | | | | | | V1: D0<br>13/06/23 | Withdrew | | | | | | | | | | | | | | |
| | G4 P4 | | | | | | V1: D0<br>13/06/23 | | | | | V2: D154<br>14/11/23 | | | | | V3: D335<br>16/04/24 | V4: D335<br>13/05/24 | | | | |
| | G4 P5 | | | | | | | | | | | V1: D0<br>06/11/23 | V2: D28<br>04/12/23 | | | | | V3: D210<br>08/05/24 | V4: D210<br>03/06/24 | | | |
| | G4 P6 | | | | | | | | | | | V1: D0<br>07/11/23 | V2: D27<br>04/12/23 | | | | | V3: D217<br>14/05/24 | V4: D217<br>11/06/24 | | | |
| | G4 P7 | | | | | | | | | | | V1: D0<br>23/11/23 | | V2: D42<br>04/01/24 | | | | | | V3: D285<br>03/07/24 | | V4: D285<br>03/09/24 |
| | G4 P8 | | | | | | | | | | | V1: D0<br>23/11/23 | | V2: D41<br>03/01/24 | | | | | V3: D223<br>10/06/24 | V4: D223<br>03/07/24 | | |
| | G4 P9 | | | | | | | | | | | | V1: D0<br>07/12/23 | V2: D35<br>11/01/24 | | | | | V3: D216<br>12/06/24 | V4: D216<br>10/07/24 | | |

Timeline of study vaccinations, showing the dates each participant received each vaccination and the dates of the two vaccination pauses due to Matrix-M® adjuvant out of specification results. Vaccinations which occurred within the -7/+14 day window in relation to the previous vaccination are shown in green; vaccinations which occurred out of window are shown in orange. G = group; P = participant; V = vaccination; D = day.

##### 3.12. Table S12: Adverse events by group.

The number and percentage of participants with at least one local AE (solicited or unsolicited) and systemic AE (solicited or unsolicited) at least possibly related to vaccination in each group is shown.

| | Delayed R78C | Delayed R78C + RH5.1 | Monthly RH5.1 | Delayed, split R78C + RH5.1 |
|---|---|---|---|---|
| Local AE | 8/8 (100%) | 8/8 (100%) | 8/8 (100%) | 8/9 (89%) |
| Systemic AE | 8/8 (100%) | 8/8 (100%) | 8/8 (100%) | 8/9 (89%) |

##### 3.13. Figure S1: Participant Reported Solicited Adverse Events

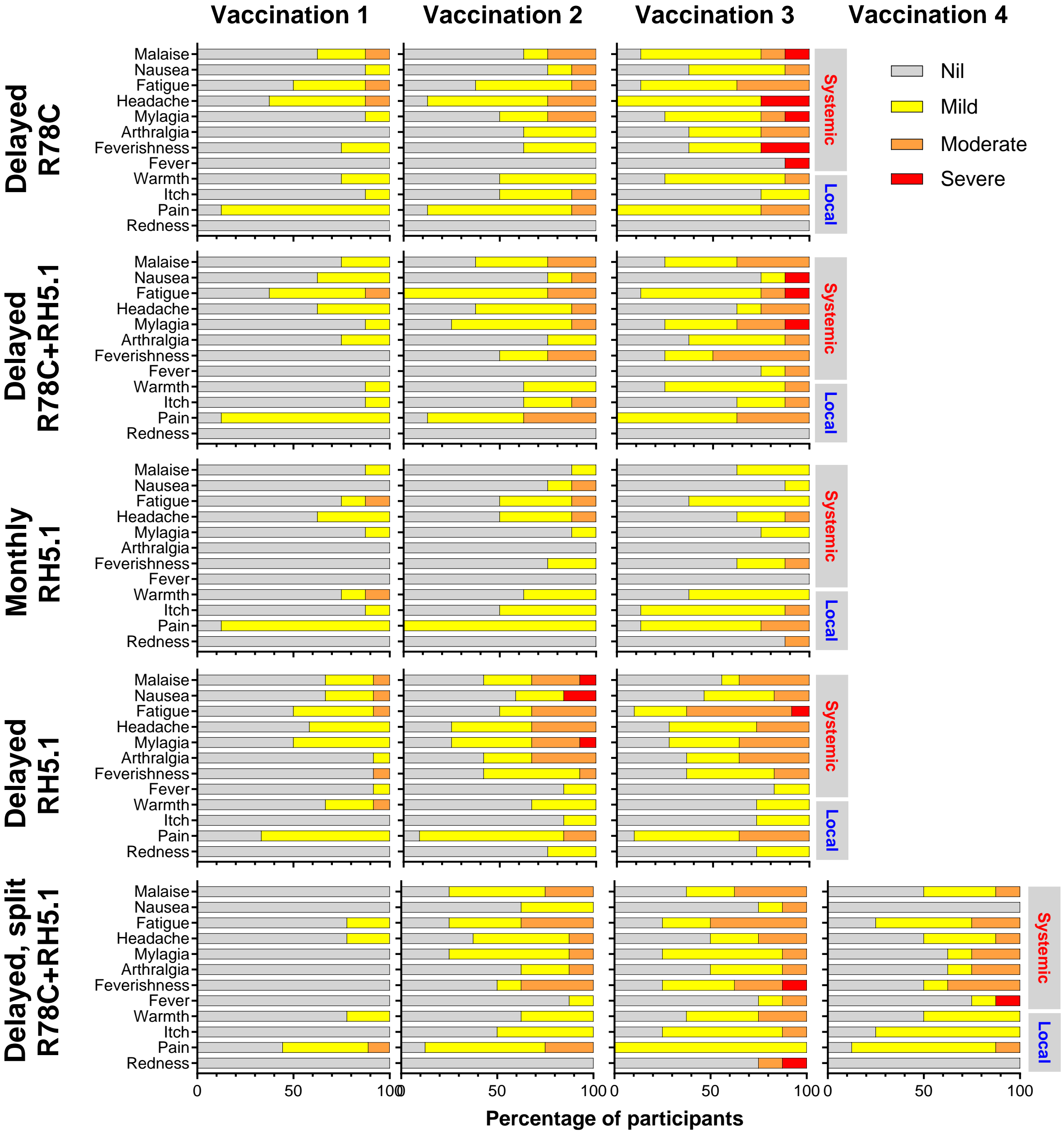

“Delayed R78C” participants received 10 μg R78C at 0, 1 and 6 months. “Delayed R78C + RH5.1” participants received 10 μg R78C plus 10 μg RH5.1 at 0, 1 and 6 months. “Monthly RH5.1” participants received 10 μg RH5.1 at 0, 1 and 2 months. “Delayed RH5.1” participants received 10 μg RH5.1 with at 0, 1 and 6 months (as part of the BIO-002 trial).[7] “Delayed, split R78C + RH5.1” participants received10 μg R78C plus 10 μg RH5.1 at 0 and 1 months, 10 μg R78C at month 6 and 10 μg RH5.1 at month 7. All vaccinations were given with 50 μg Matrix-M® adjuvant. All participants who received at least one dose of a study vaccine were analysed as part of the safety cohort. Participants were asked about the presence of systemic and local AEs on the day of each study vaccination and for the following 6 days via an electronic diary card. The maximum severity reported by each participant for each AE after each study vaccination is shown.

#### 3.14. Figure S22: Clinic Recorded Solicited Adverse Events

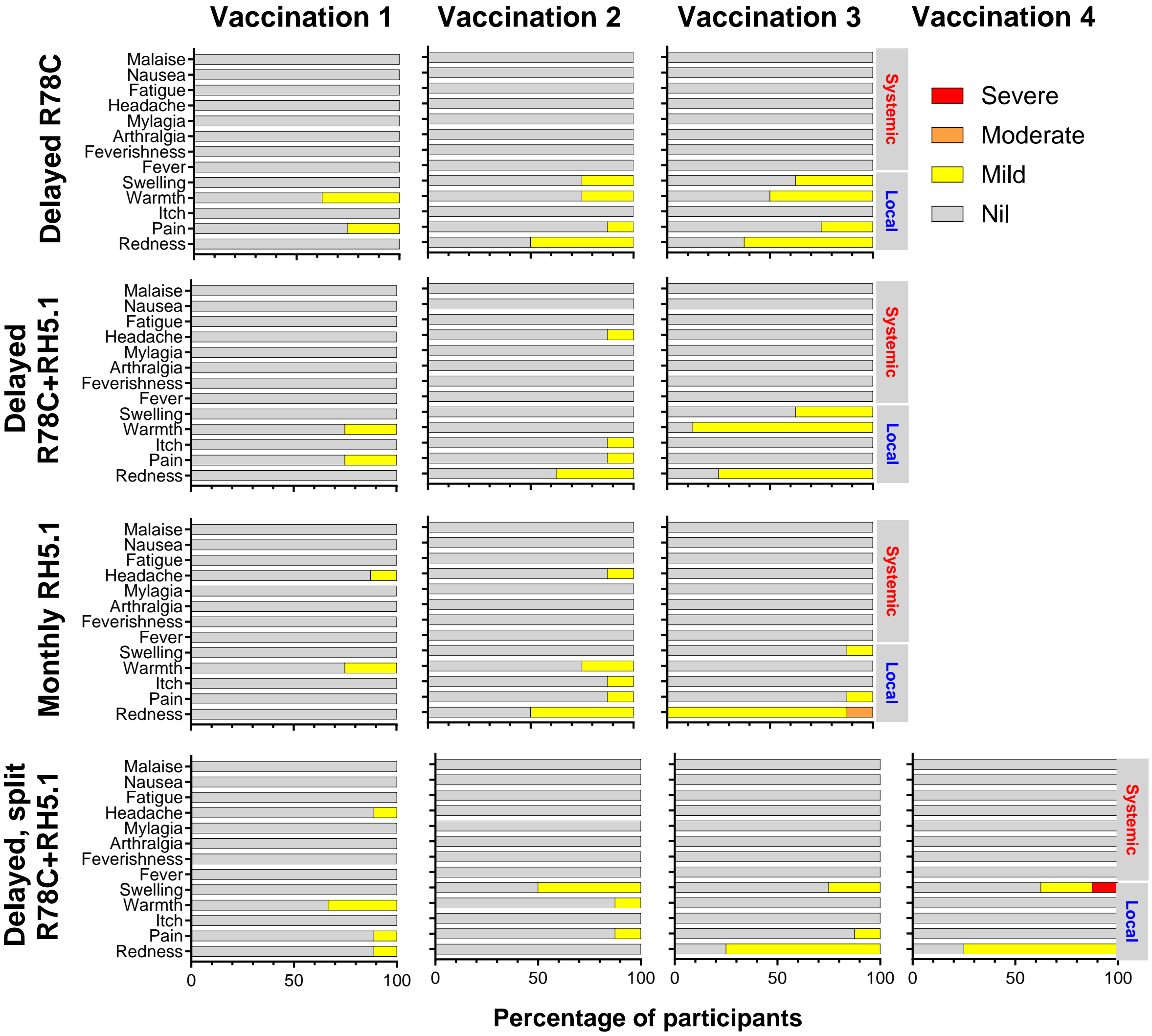

“Delayed R78C” participants received 10 μg R78C at 0, 1 and 6 months. “Delayed R78C + RH5.1” participants received 10 μg R78C plus 10 μg RH5.1 at 0, 1 and 6 months. “Monthly RH5.1” participants received 10 μg RH5.1 at 0, 1 and 2 months. “Delayed RH5.1” participants received 10 μg RH5.1 at 0, 1 and 6 months (as part of the BIO-002 trial).[7] “Delayed, split R78C + RH5.1” participants received 10 μg R78C plus 10 μg RH5.1 at 0 and 1 months, 10 μg R78C at month 6 and 10 μg RH5.1 M at month 7. All vaccinations were given with 50 μg Matrix-M® adjuvant. All participants who received at least one dose of a study vaccine were analysed as part of the safety cohort. Local and systemic adverse events were measured at clinic visits on day of vaccination and one- and seven-days post-vaccination. The maximum severity recorded for participant for each AE after each study vaccination is shown.

#### 3.15. Table S13: Unsolicited adverse events (AEs).

Unsolicited AEs were collected for 28 days following each vaccination. All AEs deemed at least possibly related to vaccination were MedDRA coded and are shown below. Group 1 (“Delayed R78C”) participants received 10 μg R78C at 0, 1 and 6 months. Group 2 (“Delayed R78C + RH5.1”) participants received 10 μg R78C plus 10 μg RH5.1 at 0, 1 and 6 months. Group 3 (“Monthly RH5.1”) participants received 10 μg RH5.1 at 0, 1 and 2 months. Group 4 (“Delayed, split R78C + RH5.1”) participants received 10 μg R78C plus 10 μg RH5.1 at 0 and 1 months, 10 μg R78C at month 6 and 10 μg RH5.1 at month 7. All vaccinations were given with 50 μg Matrix-M® adjuvant. All participants who received at least one dose of a study vaccine were analysed as part of the safety cohort.

| MedDRA code | | | Group | Preceding vaccination | Onset (days post-vaccination) | Duration (days) | Maximum severity |
|---|---|---|---|---|---|---|---|
| **System Organ Class** | **Higher Level Term** | **Preferred Term** | | | | | |
| Blood and lymphatic system disorders | Lymphatic system disorders NEC | Lymphadenopathy | 1 | V3 | 2 | 4 | Moderate |
| | | | 1 | V3 | 2 | 3 | Mild |
| | | | 3 | V3 | 0 | 6 | Mild |
| | | | 3 | V3 | 15 | 8 | Mild |
| | | | 4 | V3 | 1 | 4 | Moderate |
| | | | 4 | V4 | 1 | 77 | Mild |
| Cardiac disorders | Cardiac signs and symptoms NEC | Palpitations | 1 | V2 | 3 | 2 | Mild |
| | | | 4 | V3 | 1 | 2 | Moderate |
| Gastrointestinal disorders | Diarrhoea (excl infective) | Diarrhoea | 2 | V1 | 0 | 2 | Mild |
| | | | 2 | V1 | 3 | 2 | Mild |
| | | | 2 | V2 | 0 | 1 | Moderate |
| | Gastrointestinal and abdominal pains (excl oral and throat) | Abdominal pain upper<br>Abdominal pain | 4 | V2 | 0 | 1 | Moderate |
| | | | 2 | V1 | 4 | 2 | Mild |
| | | Vomiting | 2 | V3 | 0 | 2 | Moderate |

| | | | | | | | |
|---|---|---|---|---|---|---|---|
| | Nausea and vomiting symptoms | | 4 | V2 | 0 | 1 | Mild |
| | | | 2 | V2 | 0 | 1 | Moderate |
| | | Nausea | 3 | V2 | 7 | 5 | Moderate |
| | Oral soft tissue signs and symptoms | Oropharyngeal pain | 1 | V1 | 0 | 9 | Moderate |
| | | | 1 | V2 | 2 | 2 | Mild |
| | | | 1 | V3 | 3 | 2 | Mild |
| | | | 2 | V2 | 3 | 2 | Mild |
| | | | 2 | V3 | 5 | 9 | Moderate |
| | | | 3 | V1 | 1 | 1 | Mild |
| General disorders and administration site conditions | Asthenic conditions | Fatigue | 3 | V2 | 7 | 40 | Mild |
| | | | 3 | V1 | 1 | 11 | Moderate |
| | Feelings and sensations NEC | Chills | 4 | V2 | 0 | 3 | Moderate |
| | | | 3 | V2 | 1 | 2 | Mild |
| | Pain and discomfort NEC | Chest pain | 1 | V3 | 2 | 2 | Mild |
| | | Axillary pain | 4 | V1 | 6 | 3 | Mild |
| Injury, poisoning and procedural complications | Vaccination site reactions | Vaccination site swelling | 4 | V4 | 1 | 20 | Severe |
| | | | 4 | V3 | 1 | 3 | Moderate |
| | | Vaccination site irritation | 3 | V1 | 8 | 2 | Mild |
| | | Vaccination site bruising | 3 | V3 | 4 | 3 | Mild |
| Musculoskeletal and connective tissue disorders | Joint related signs and symptoms | Joint range of motion decreased | 1 | V3 | 1 | 3 | Moderate |
| | Musculoskeletal and connective tissue conditions NEC | Musculoskeletal stiffness | 1 | V3 | 2 | 3 | Mild |
| | Musculoskeletal and connective tissue pain and discomfort | Neck pain | 1 | V3 | 1 | 4 | Moderate |
| | | Back pain | 1 | V1 | 2 | 3 | Mild |
| | | Pain in extremity | 1 | V1 | 4 | 3 | Moderate |
| | | | 3 | V2 | 3 | 26 | Mild |
| | | | 3 | V1 | 1 | 1 | Mild |
| Nervous system disorders | Headaches NEC | Headache | 1 | V2 | 7 | 3 | Mild |
| | | | 1 | V2 | 16 | 2 | Mild |
| | | | 3 | V1 | 8 | 2 | Mild |
| | | | 3 | V2 | 7 | 5 | Moderate |
| | Neurological signs and symptoms NEC | Dizziness | 1 | V2 | 0 | 4 | Mild |
| | | | 1 | V2 | 0 | 2 | Moderate |
| | | | 2 | V2 | 0 | 1 | Moderate |
| | | | 4 | V3 | 1 | 2 | Moderate |
| | | Brain fog | 3 | V3 | 1 | 3 | Moderate |
| | Paraesthesias and dysaesthesias | Paraesthesia | 1 | V1 | 0 | 1 | Mild |
| | | Hypoaesthesia | 2 | V1 | 0 | 1 | Mild |
| Respiratory, thoracic and | Nasal congestion and inflammations | Nasal congestion | 1 | V1 | 0 | 2 | Mild |
| | | | 1 | V1 | 3 | 9 | Moderate |
| | | | 1 | V2 | 1 | 2 | Mild |

| | | | | | | | |
|---|---|---|---|---|---|---|---|
| mediastinal disorders | Upper respiratory tract infections NEC | Upper respiratory tract infection | 1 | V3 | 6 | 11 | Mild |
| | | | 2 | V2 | 6 | 6 | Mild |
| | | | 3 | V1 | 3 | 12 | Mild |
| | Upper respiratory tract signs and symptoms | Dysphonia | 2 | V1 | 1 | 4 | Moderate |
| Skin and subcutaneous tissue disorders | Erythemas | Chillblains | 3 | V1 | 5 | 5 | Mild |

#### 3.16. Table S14: Laboratory abnormalities

All participants reporting mild (grade 1) or higher severity laboratory abnormalities in the 28 days post-vaccination are shown. N=8 for Groups 1-3 and N=9 for Group 4. Grade 1 = mild; Grade 2 = moderate; Grade 3 = severe.

| Laboratory abnormality | Delayed R78C | | | | Delayed R78C+RH5.1 | | | | Monthly RH5.1 | | | | Delayed, split R78C+RH5.1 | | | |
|---|---|---|---|---|---|---|---|---|---|---|---|---|---|---|---|---|
| | **No. of participants** | **Grade** | | | **No. of participants** | **Grade** | | | **No. of participants** | **Grade** | | | **No. of participants** | **Grade** | | |
| | | **1** | **2** | **3** | | **1** | **2** | **3** | | **1** | **2** | **3** | | **1** | **2** | **3** |
| Anaemia | 1 (13%) | 1 (13%) | 0 | 0 | 1 (13%) | 1 (13%) | 0 | 0 | 0 | 0 | 0 | 0 | 0 | 0 | 0 | 0 |
| Leukocytosis | 0 | 0 | 0 | 0 | 1 (13%) | 1 (13%) | 0 | 0 | 1 (13%) | 1 (13%) | 0 | 0 | 0 | 0 | 0 | 0 |
| Leucopaenia | 1 (13%) | 1 (13%) | 0 | 0 | 0 | 0 | 0 | 0 | 1 (13%) | 1 (13%) | 0 | 0 | 2 (22%) | 2 (22%) | 0 | 0 |
| Lymphopaenia | 1 (13%) | 1 (13%) | 0 | 0 | 1 (13%) | 1 (13%) | 0 | 0 | 1 (13%) | 1 (13%) | 0 | 0 | 0 | 0 | 0 | 0 |
| Neutropaenia | 2 (25%) | 2 (25%) | 0 | 0 | 0 | 0 | 0 | 0 | 1 (13%) | 1 (13%) | 0 | 0 | 1 (11%) | 1 (11%) | 0 | 0 |
| Eosinophilia | 0 | 0 | 0 | 0 | 0 | 0 | 0 | 0 | 1 (13%) | 1 (13%) | 0 | 0 | 2 (22%) | 2 (22%) | 0 | 0 |
| Elevated urea | 1 (13%) | 1 (13%) | 0 | 0 | 1 (13%) | 1 (13%) | 0 | 0 | 1 (13%) | 1 (13%) | 0 | 0 | 0 | 0 | 0 | 0 |
| Hyperkalaemia | 0 | 0 | 0 | 0 | 0 | 0 | 0 | 0 | 0 | 0 | 0 | 0 | 1 (11%) | 0 | 0 | 1 (11%) |
| Elevated alanine aminotransferase | 0 | 0 | 0 | 0 | 0 | 0 | 0 | 0 | 3 (38%) | 3 (38%) | 0 | 0 | 2 (22%) | 2 (22%) | 0 | 0 |
| Elevated alkaline phosphatase | 0 | 0 | 0 | 0 | 0 | 0 | 0 | 0 | 0 | 0 | 0 | 0 | 2 (22%) | 2 (22%) | 0 | 0 |
| Elevated bilirubin | 0 | 0 | 0 | 0 | 0 | 0 | 0 | 0 | 2 (25%) | 0 | 2 (25%) | 0 | 1 (11%) | 0 | 0 | 1 (11%) |

##### 3.17. **Table S15: Descriptive summary of R+C+R ELISA.**

Medians and ranges are presented for each group (see **Table S1**). V2 = second vaccination; FV= final vaccination. n=8 per time point per group, other than Day 0 where groups are pooled and n=32. n/a = no samples collected (as per protocol).

| | **Time point** | | | | | | | |
|---|---|---|---|---|---|---|---|---|
| **Group** | **Day 0 (Baseline)** | | **V2+14** | | **FV+14** | | **FV+6mo** | |
| | **Median (AU)** | **Range (AU)** | **Median (AU)** | **Range (AU)** | **Median (AU)** | **Range (AU)** | **Median (AU)** | **Range (AU)** |
| Delayed R78C | 10 | 1-67 | 31,284 | 8,096-69,121 | 69,113 | 36,468-212,240 | 25,947 | 8,518-92,575 |
| Delayed R78C+RH5.1 | | | 37,698 | 25,620-281,117 | 143,395 | 39,449-808,849 | 39,815 | 13,662-153,288 |
| Monthly RH5.1 | | | 36,870 | 7,302-49,582 | 60,251 | 23,115-88,671 | 4,326 | 1,127-18,549 |
| Delayed, split R78C+RH5.1 | | | 51,771 | 11,339-213,243 | 118,751 | 67,544-347,151 | 69,038 | 20,902-203,111 |
| Delayed RH5.1 | 14 | 5-172 | 12,458 | 699-43,881 | 46,257 | 10,474-71,980 | n/a | n/a |

#### 3.18. Figure S3: Anti-RH5.1, anti-CyRPA, and anti-RIPR serum IgG antibody responses to vaccination with R78C and RH5.1 alone or in combination, aligned by timing of final vaccination.

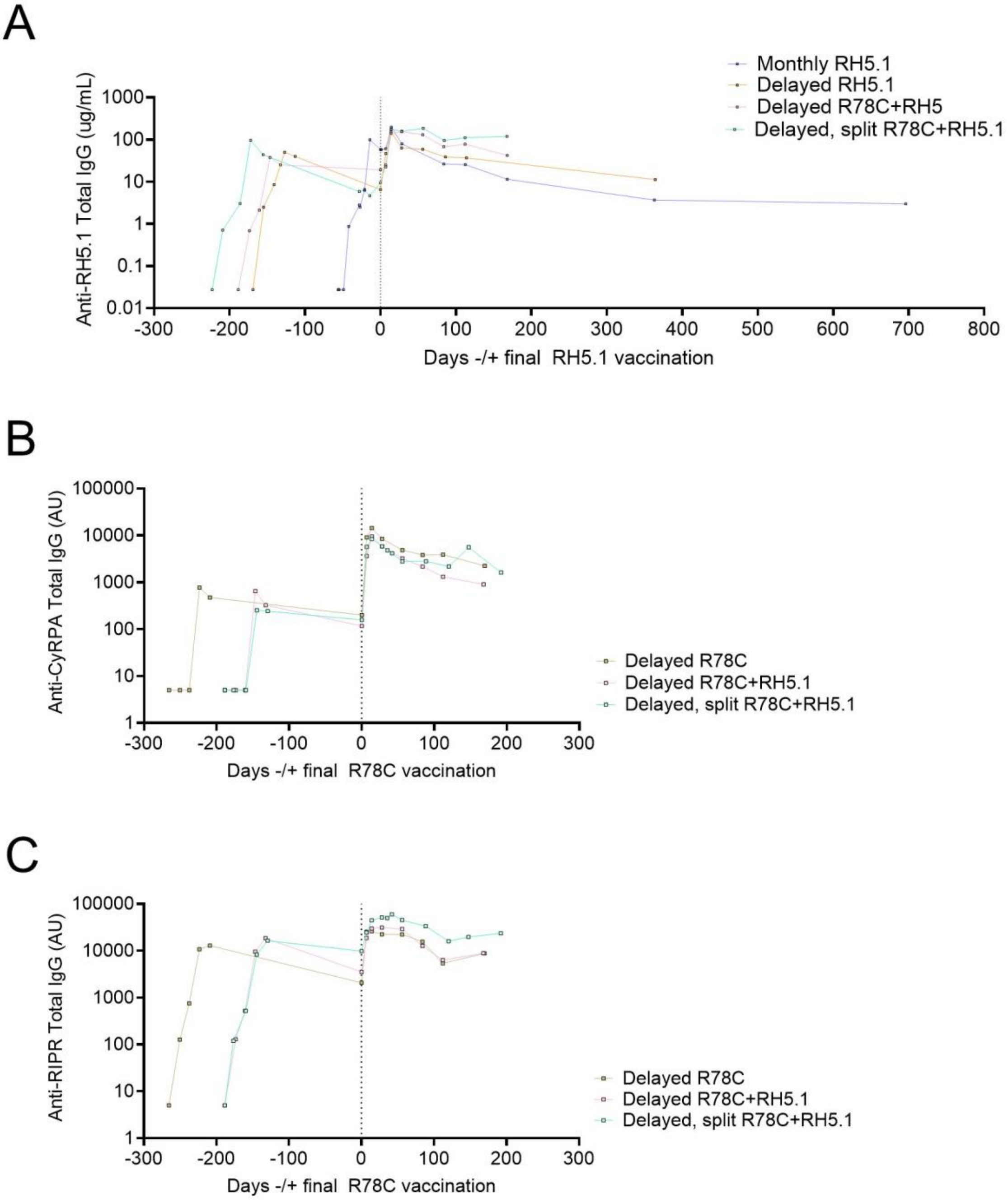


Antigen-specific serum IgG was measured from pre-vaccination baseline (Day 0) to either 6 months or 2 years after final vaccination (FV), depending on group, by standardised ELISA for anti-RH5.1 (**A**), anti-CyRPA (**B**), and anti-RIPR (**C**). The median number of days between each participant clinic visit from the date of FV was calculated per group. Longitudinal IgG data were plotted to align for timing of FV (dotted line). Previously published equivalent data were included from the “Delayed RH5.1” group from NCT06141057 where available in (A).[7] For the “Delayed, split R78C+RH5.1” group, final vaccination was either RH5.1 (**A**), or R78C (**B, C**). Points and lines represent medians.

#### 3.19. Figure S4: Anti-RH5.1, anti-CyRPA, and anti-RIPR serum IgG antibody responses 2 weeks after final vaccination with R78C and RH5.1 alone or in combination.

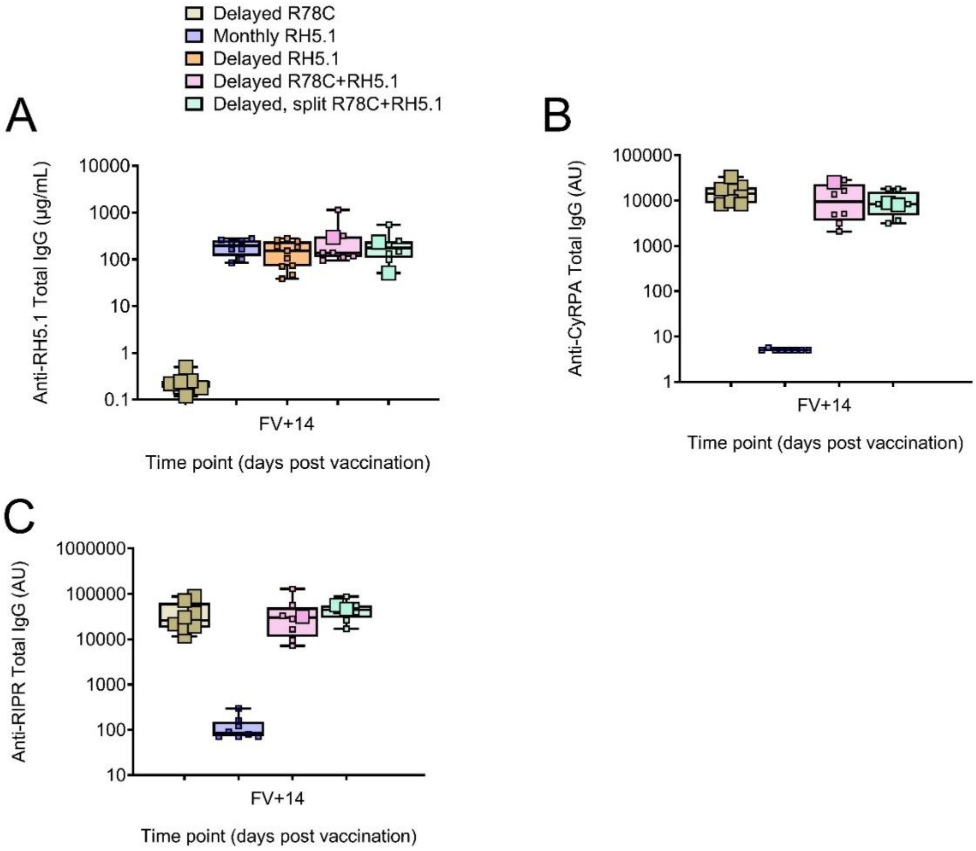


Antigen-specific serum IgG was measured at 2 weeks after final vaccination (FV+14) by standardised ELISA for anti-RH5.1 (**A**), anti-CyRPA (**B**), and anti-RIPR (**C**). Previously published equivalent data were included from the “Delayed RH5.1” group from NCT06141057 where available (**A**).[7] Participants vaccinated outside of the protocol scheduled regimen are indicated with large symbols. In all graphs, each point represents a single sample. Boxes show median and interquartile ranges, with error bars indicating minimum and maximum values. Kruskal-Wallis tests were performed between groups for each antigen-specific antibody at FV+14, with Dunn’s correction for multiple comparisons (excluding groups not vaccinated with respective antigens). Significant p values are annotated on the graph (none).

#### 3.20. Figure S5: RH5-specific antibody subclass/isotype measurement. Anti-RH5.1 isotype, subclass, and IgG avidity responses following vaccination with RH5.1 alone or in combination with R78C.

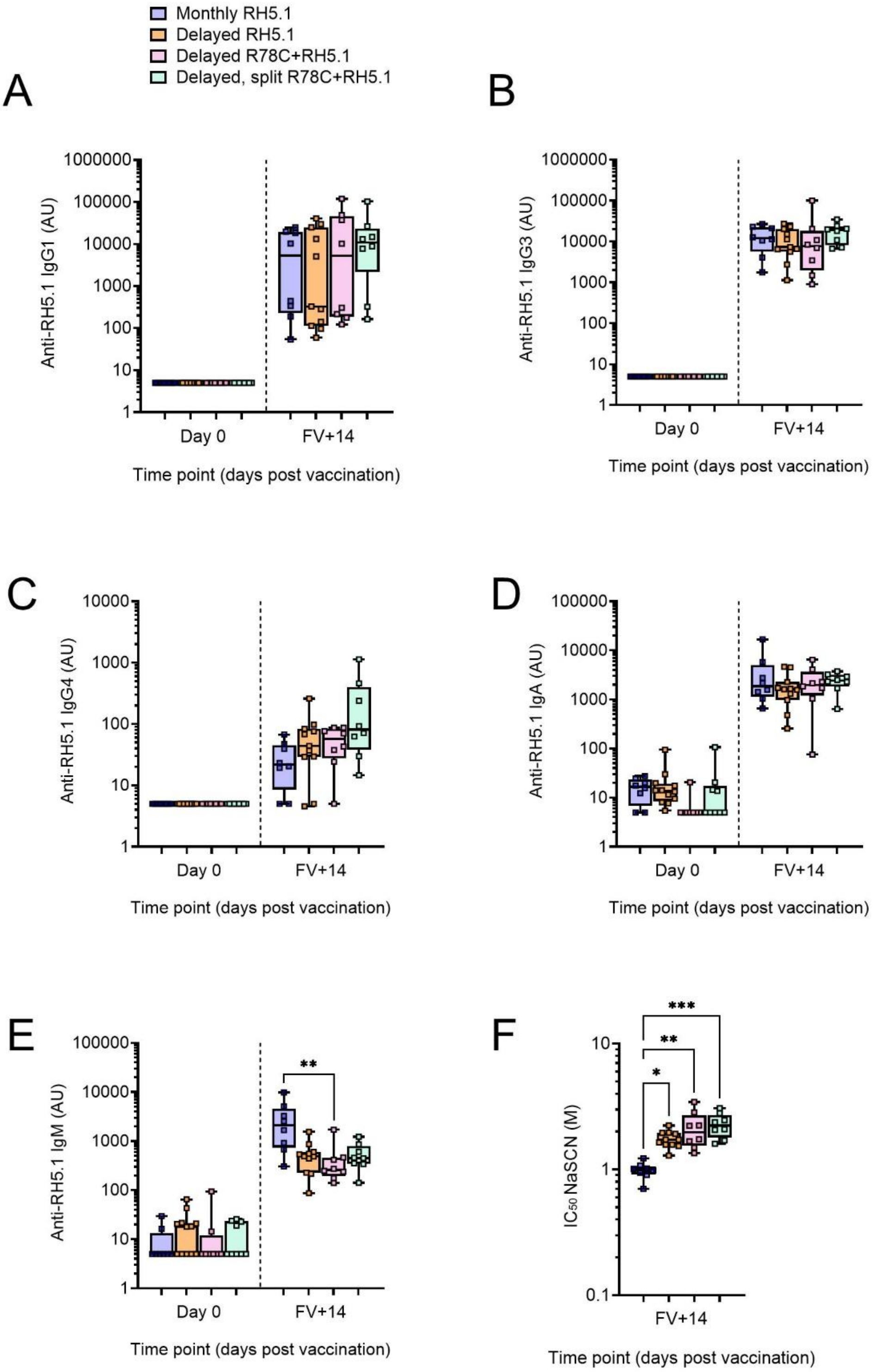


Standardised ELISAs were performed to compare anti-RH5.1 serum IgG1 (**A**), IgG3 (**B**), IgG4 (**C**), IgA (**D**) and IgM (**E**) responses at pre-vaccination baseline (Day 0) and 2 weeks after final vaccination (FV+14). A NaSCN displacement assay was used to compare avidity of anti-RH5.1 IgG at FV+14 only (**F**). Previously published equivalent data were included from the “Delayed RH5.1” group from NCT06141057 where available (**A-F**).[7] Post-vaccination responses were compared between groups post-hoc with Kruskal Wallis tests with Dunn’s correction for multiple comparisons. In all graphs, each point represents a single sample. Boxes show median and interquartile ranges, with error bars indicating minimum and maximum values. Significant p values are annotated on the graph. *** $p<0.001$, ** $p<0.01$, * $p< 0.05$.

#### 3.21. Table S16: Descriptive summary of GIA at 2 weeks post-final vaccination.

Medians and ranges are presented for each group (see Table S1).

| Group | n | Median (%) | Range (%) |
|---|---|---|---|
| Delayed R78C | 8 | 25·7 | 14·0 – 49·3 |
| Monthly RH5.1 | 8 | 35·3 | 8·0 – 45·7 |
| Delayed R78C+RH5.1;<br>Delayed, split R78C+RH5.1 | 16 | 51·4 | 28·7 – 96·3 |
| Delayed RH5.1 | 10 | 27·7 | -2·4 – 42·1 |

#### 3.22. Figure S6: Functional parasite growth inhibition activity (GIA) induced by vaccination with R78C and RH5.1 alone or in combination (post-hoc analysis).

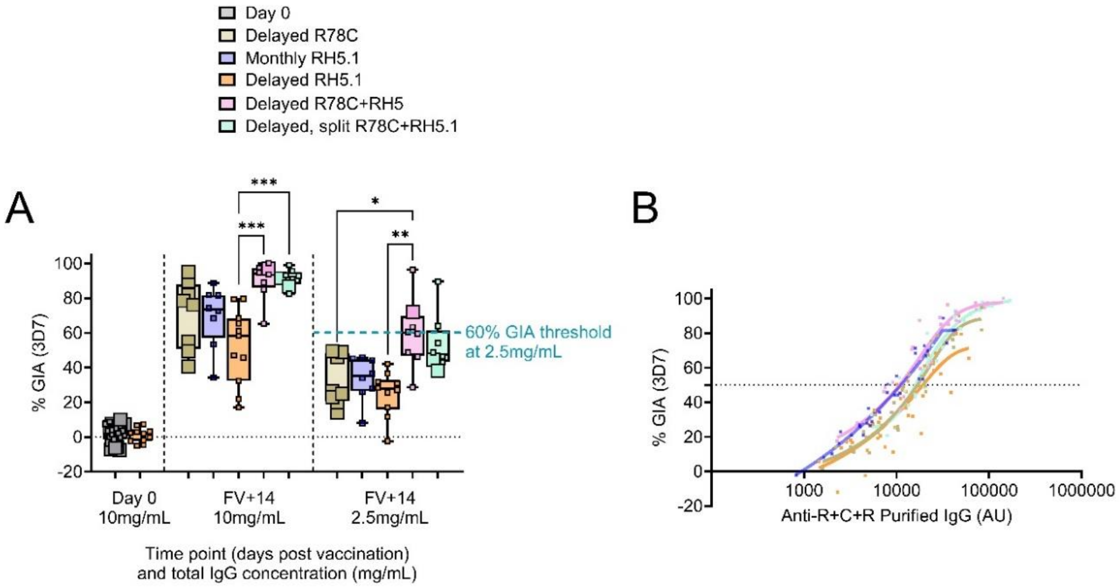


*In vitro* GIA was analysed with total IgG purified from pre-vaccination baseline (Day 0) or 2 weeks after final (third) vaccination (FV+14) serum. All samples were screened at 10 mg/mL IgG, followed by a titration to 5 mg/mL, 2·5 mg/mL, and 1·25 mg/mL IgG for samples with >20% GIA at the initial 10mg/mL screen. Purified

IgG from the “Delayed RH5.1” group in NCT06141057 were run in parallel in the GIA assay and are included for comparison.[7] Kruskal-Wallis tests were performed post-hoc between groups at 10 mg/mL and 2·5 mg/mL total IgG concentration for the FV+14 time points, with Dunn’s correction for multiple comparisons (**A**). Participants vaccinated outside of the protocol scheduled regimen are indicated with large symbols. A dotted lined indicates the 60% GIA threshold at 2.5 mg/mL total purified IgG associated with clinical protection in the Aotus model.[22] Note “Delayed R78C+RH5.1” and "Delayed, split R78C+RH5.1” are here analysed separately (see **Figure 3** for pre-defined pooled analyses). The relationship between GIA data from the dilution series and the anti-R+C+R IgG response as measured by ELISA in the total purified IgG samples was used to determine “functional quality” of the total vaccine-induced anti-R+C+R IgG response (**B**). Non-linear five-parameter regression curves (constrained to >0% and <100 % GIA) are shown for both groups. The concentration of anti-R+C+R-specific polyclonal IgG that gives 50% GIA ($EC_{50}$) can be inferred from the dotted line. In all graphs, each point represents a single sample. Boxes show median and interquartile ranges, with error bars indicating minimum and maximum values. Significant p values are annotated on the graph. *** $p<0.001$, ** $p<0.01$, * $p<0.05$.

#### 3.23. Figure S7: *Ex vivo* GIA at 2·5 mg/mL total IgG by parasite isolate and group.

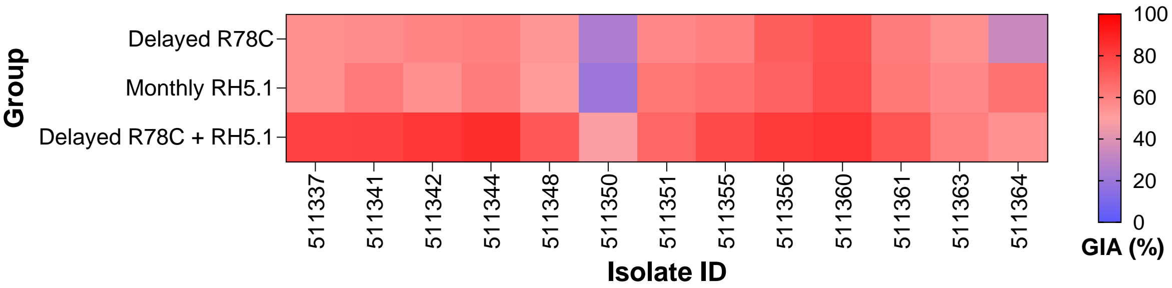


Heat map showing the mean percent GIA of two technical replicates for purified serum total IgG from three vaccination groups tested against each parasite isolate.

#### 3.24. Table S17: Genomic sequencing of Senegalese field isolates.

Single nucleotide polymorphisms (SNPs) identified in the sequence for each antigen are shown relative to the reference 3D7 parasite genome. WT = wild-type. Totals are n (%).

| Isolate ID | RH5 | Haplotype proportions | CYRPA | Haplotype proportions | RIPR | Haplotype proportions |
| --- | --- | --- | --- | --- | --- | --- |
| 511337 | C203Y+F505Y | 100% | WT | 100% | V190A | 100% |
| 511341 | C203Y+K429N | 100% | WT | 100% | WT | 100% |
| 511342 | C203Y | 84% | WT | 73% | V190A | 100% |

| | | | | | | |
|---|---|---|---|---|---|---|
| | WT | 16% | N270T | 27% | | |
| 511344 | C203Y | 100% | WT | 100% | V190A+N228K | 100% |
| 511348 | C203Y | 100% | WT | 100% | I1039M | 100% |
| 511350 | C203Y | 100% | WT | 100% | WT | 100% |
| 511351 | C203Y | 100% | WT | 100% | Q737K | 100% |
| 511355 | WT | 93% | WT | 100% | Y259H+Q992H | 95% |
| | C203Y | 7% | | | WT | 5% |
| 511356 | WT | 100% | WT | 100% | Y259H+Q992H | |
| 511360 | C203Y | 100% | WT | 97% | WT | 100% |
| | | | I196F | 3% | | |
| 511361 | C203Y | 100% | WT | 100% | A444V | 100% |
| 511363 | C203Y+V371I | 100% | WT | 100% | V190A | 100% |
| 511364 | C203Y | 100% | WT | 100% | P784Q | 100% |
| **Total isolates** | 13 | | 13 | | 13 | |
| **Wild-type** | 1 (8%) | | 11 (85%) | | 3 (23%) | |
| **Variant** | 10 (77%) | | 0 | | 9 (69%) | |
| **Mixed** | 2 (15%) | | 2 (15%) | | 1 (8%) | |
